# Foundation model representations for continuous glucose monitoring do not yet consistently outperform three interpretable features

**DOI:** 10.64898/2026.11.28.26369190

**Authors:** Hikaru Sugimoto

## Abstract

Daily glucose fluctuations may reveal metabolic dysfunction beyond static measurements. Although foundation models trained on continuous glucose monitoring (CGM) data offer opportunities to characterize metabolic dysfunction, whether they improve metabolic phenotype prediction beyond interpretable glucose features remains unclear. Here, we benchmarked frozen representations from six CGM foundation models against a model using three interpretable features (mean, standard deviation, and autocorrelation) across 13 cohorts from five countries, assessing dysglycaemia, insulin resistance, and insulin secretion. Foundation model representations did not consistently outperform the three-feature baseline, and adding them to these features provided no statistically supported improvement in predictive performance. Autocorrelation, which is not routinely included in standard CGM summaries, was less readily decoded from model representations than mean or standard deviation, yet its inclusion yielded nominal predictive gains in several settings. These findings provide an interpretable benchmark for CGM-based metabolic phenotyping and highlight autocorrelation as a candidate source of additional predictive information.

## Introduction

Continuous glucose monitoring (CGM) captures glucose dynamics in daily life and holds promise for detecting metabolic dysfunction and informing diabetes prevention^1,2^. Although CGM provides rich temporal information, conventional assessments typically rely on a few summary metrics, such as mean glucose and measures of glucose variability, that may not fully capture the complexity of glucose dynamics. Foundation models, a transformative paradigm in artificial intelligence, offer a potential approach to extracting such information. These models are pretrained on large amounts of unlabelled data and convert each input into a numerical representation (embedding) that can be reused for many prediction tasks. They have achieved remarkable success in language and vision, with applications now expanding into biomedical research^3^. In the field of CGM, recent foundation models, including GluFormer^4^, CGMformer^5^ and GlucoFM^6^, have demonstrated promising performance in predicting metabolic phenotypes and future clinical outcomes^4^. However, these models have mainly been compared with HbA1c, the glucose management indicator^7^, conventional CGM metrics or other foundation models^4–6^. It therefore remains unclear whether these models extract predictive information that simple features miss, or whether a small number of interpretable features can achieve comparable performance. Answering this question is necessary to establish what foundation models add to CGM-based metabolic phenotyping.

Several observations suggest that simple features may be difficult to surpass. First, complex models have not consistently outperformed simpler alternatives in gene perturbation modelling, single-cell analysis or clinical risk prediction^8–10^. Second, glucose trajectories are only indirect observations of the underlying metabolic system. Mathematical models describe key aspects of glucose–insulin regulation using relatively few parameters^11–14^, and distinct physiological states can generate similar glucose trajectories^15,16^. Both points may limit how much information about underlying metabolic processes can be recovered from CGM alone. Third, conventional CGM metrics are highly correlated with one another^17,18^, and most between-person variation in these metrics is captured by three dimensions: mean glucose, the standard deviation (SD) of glucose, and the variance of the autocorrelation function across time lags (AC_Var), which summarizes the temporal structure of glucose fluctuations^19–21^. Together, these observations raise the possibility that these three features already capture much of the information in CGM relevant to metabolic phenotype prediction. Conversely, if foundation models do extract predictive information beyond these features, identifying that information could reveal aspects of glucose regulation that conventional metrics overlook, generate new hypotheses about metabolic physiology, and point to new biomarkers of metabolic dysfunction. Determining whether foundation-model representations provide additional predictive value therefore matters for evaluating CGM foundation models, for understanding glucose physiology and for future clinical applications.

Here, we benchmarked frozen representations from six CGM foundation-model implementations (GlucoPRISM^22^, CGMformer^5^, GlucoFM^6^, CGM-JEPA, X-CGM-JEPA^23^ and GluFormer^4^) against a model using only mean glucose, SD and AC_Var. Across 13 cohorts from five countries, we assessed prediction of HbA1c, dysglycaemia, insulin resistance and insulin secretion. We used the cross-cohort classification benchmark introduced with GlucoFM and used in the GlucoPRISM study, in which models are trained in one cohort and tested in another, together with additional within-cohort and cross-cohort evaluations. We asked two questions: whether foundation-model representations predicted these outcomes better than the three features, and whether adding the representations to the three features improved prediction. Although foundation models achieved higher point estimates on some individual tasks, none showed a statistically supported advantage when results were averaged within each evaluation setting, and adding their representations provided no statistically supported gain. AC_Var was less readily recovered from the model representations than mean glucose or SD, and adding it to mean glucose and SD yielded nominal gains in several settings.

## Results

### Study design

We compared 11 representations of CGM recordings (**Fig. 1a**): a three-feature model (mean glucose, SD and AC_Var), a two-feature ablation without AC_Var (Mean + SD) and nine sets of embeddings from six foundation models (FMs). GlucoPRISM, GlucoFM and GluFormer-tiny contributed one set each; CGM-JEPA and X-CGM-JEPA were evaluated both as versions retrained on a common corpus and as the original author checkpoints; and CGMformer embeddings were extracted either with padding positions excluded or with the released extractor. Unless otherwise stated, CGM-JEPA and X-CGM-JEPA denote the retrained versions and CGMformer the extraction with padding excluded. The evaluation included 1,382 participant records with at least one evaluated outcome across 13 cohorts, spanning individuals without diagnosed diabetes and individuals with type 1 diabetes mellitus (T1DM) or type 2 diabetes mellitus (T2DM). Recordings were obtained using Dexcom, FreeStyle Libre or iPro sensors at 5- or 15-min intervals. Cohort characteristics, recording details and roles in model training are summarized in **Fig. 1b** and **Methods**. All encoders were frozen, that is, their pretrained weights were not updated, and all representations were evaluated using the same simple prediction model (read-out): logistic regression for classification and ridge regression for continuous outcomes. In cross-cohort analyses, models were trained exclusively on source cohorts and applied to target cohorts without further training, hyperparameter tuning or recalibration using target outcomes. We first assessed predictive performance across five benchmark settings: cross-cohort classification of dysglycaemia and insulin resistance; cross-cohort prediction of HbA1c, homeostasis model assessment of insulin resistance (HOMA-IR) and steady-state plasma glucose (SSPG); transfer to the Matsuda index; transfer of the disposition index; and within-cohort prediction of insulin and C-peptide concentrations and diabetes duration (**Fig. 2a**). We then examined sensitivity to read-out choice, training-set size, recording duration and cohort selection (**Fig. 2b–d**), evaluated prediction consistency across simultaneously worn sensors (**Fig. 2e, f**), and assessed the incremental predictive value and information represented in FM embeddings (**Fig. 3**).

**Fig. 1:**
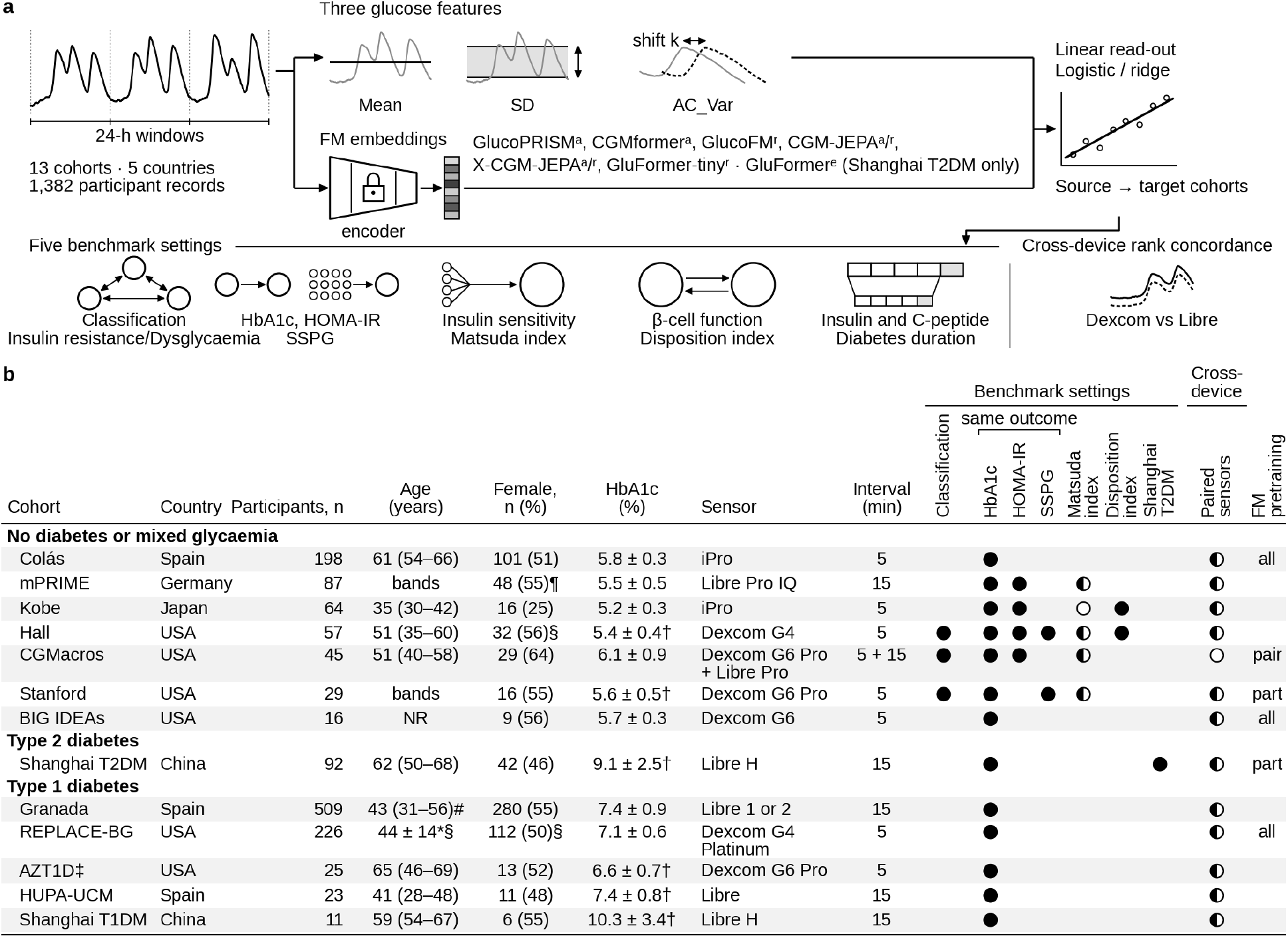
Study design and cohort characteristics. **a**, Overview of the analytical framework and benchmark tasks. Each 24-h continuous glucose monitoring (CGM) window was represented by either three summary features (Mean, mean glucose; SD, standard deviation of glucose; AC_Var, variance of the autocorrelation function across time lags of 5–150 min) or embeddings generated by a foundation model (FM) encoder. For each task, linear prediction heads of the same type were fitted to source-cohort data and applied to target cohorts without retraining. In the five-trait Shanghai T2DM setting, we evaluated prediction heads using within-cohort nested cross-validation. Superscripts indicate FM provenance: ᵃ, author-released checkpoint; ʳ, common-corpus retrained version; ᵉ, author-released embeddings; CGM-JEPA and X-CGM-JEPA were evaluated in both forms (ᵃ/ʳ) and CGMformer with two extraction procedures (Methods). Five benchmark settings were evaluated: (1) classification of insulin resistance and dysglycaemia; (2) cross-cohort prediction of HbA1c, HOMA-IR and SSPG (same-outcome transfer); (3) transfer of Matsuda index prediction to the Kobe cohort; (4) bidirectional transfer of disposition index prediction between the Hall and Kobe cohorts; and (5) within-cohort prediction of insulin and C-peptide concentrations and diabetes duration in the Shanghai T2DM cohort. Cross-device rank concordance was evaluated using simultaneous Dexcom and FreeStyle Libre recordings from the CGMacros cohort. **b**, Cohort characteristics and roles across benchmark settings. The cohorts comprised 1,382 participant records contributing to at least one benchmark outcome; individual analyses used the subsets with the relevant outcome and eligible recordings (Methods). The bracket marks the three outcomes of same-outcome transfer. For CGMacros, “5 + 15” denotes a 5-min and a 15-min sensor worn simultaneously. Filled, half-filled and open circles indicate cohorts used as both source and target, source only or for evaluation only, respectively; blank cells indicate that a cohort was not used in the corresponding setting. In the FM pretraining column, “all” indicates the use of CGM data from all cohort participants, whereas “part” indicates that only participants without complete clinical profiles as defined in the GlucoPRISM release were used (Methods); these included none of the 29 Stanford participants analysed here and 31 of the 92 Shanghai T2DM participants. The pretraining column describes the five encoders distributed with GlucoPRISM; the original CGM-JEPA and X-CGM-JEPA checkpoints had been pretrained on data that included most of the Stanford and Colás participants analysed here, and CGMformer and the original GluFormer on other data. For CGMacros, “pair” indicates that paired sensor recordings were used to calibrate GlucoPRISM’s augmentation. Age is presented as median (interquartile range), except for REPLACE-BG (*, mean ± SD); HbA1c is presented as mean ± SD. For cohorts with age reported only in categories (bands, as coded in the source data), the distributions were as follows: mPRIME, 18–29 years (n = 9), 30–39 years (n = 18), 40–49 years (n = 19), 50–59 years (n = 21), 60–69 years (n = 16) and 70–79 years (n = 4); Stanford, 30–39 years (n = 2), 50–59 years (n = 17), 60–69 years (n = 8) and 70–79 years (n = 2). NR, not reported or unavailable. †, laboratory measurements (HbA1c and, for Hall and Stanford, insulin-resistance labels) not confirmed to be contemporaneous with CGM; ‡, automated insulin delivery; §, cohort-level value obtained from the original publication; ¶, female sex coded as 1 in the mPRIME data dictionary; #, year of the selected HbA1c measurement minus year of birth. HOMA-IR, homeostasis model assessment of insulin resistance; SSPG, steady-state plasma glucose; T1DM, type 1 diabetes mellitus; T2DM, type 2 diabetes mellitus.

**Fig. 2:**
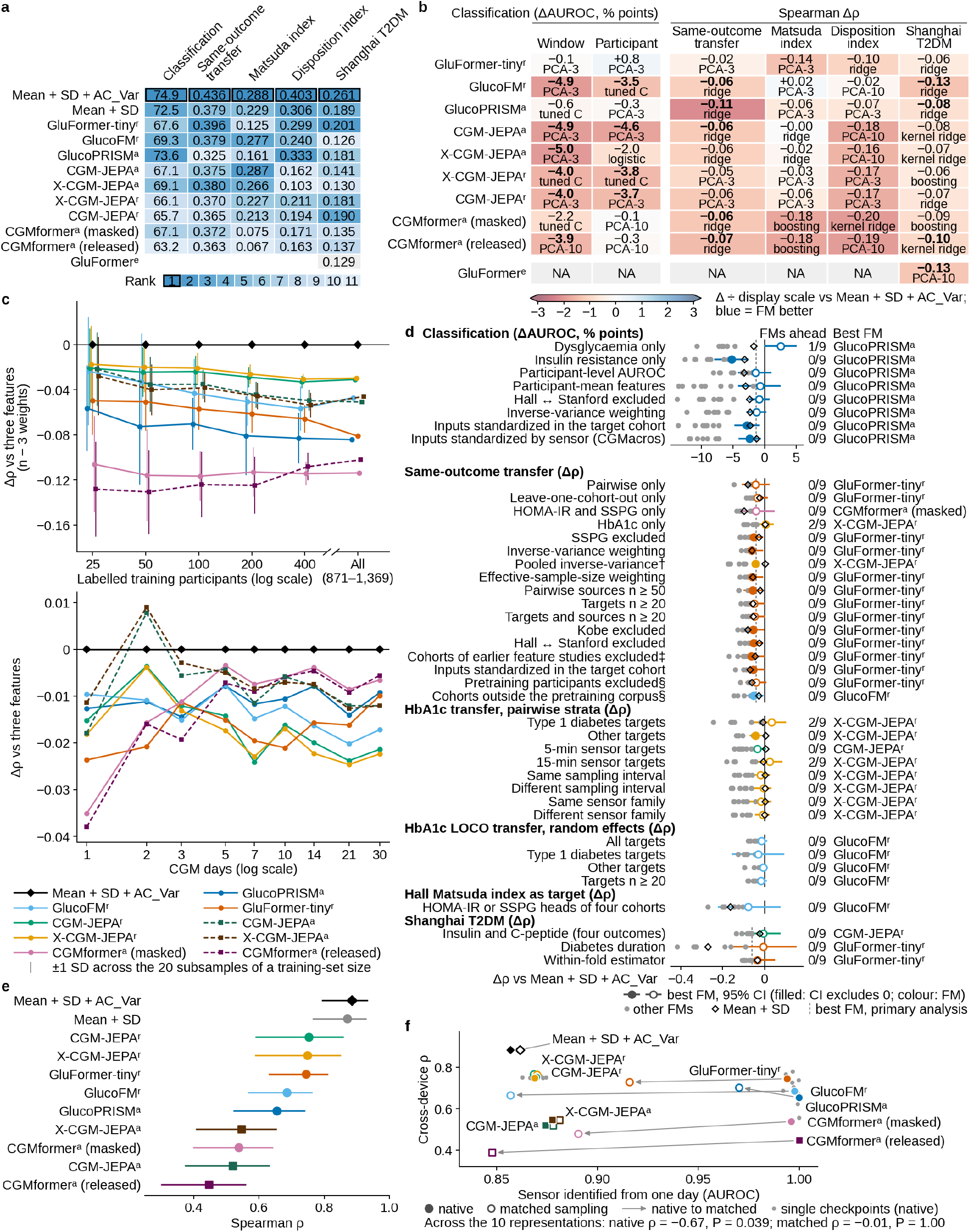
Foundation models do not consistently outperform a three-feature model. **a**, Mean predictive performance across benchmark settings, expressed as the area under the receiver operating characteristic curve (AUROC, %) for classification tasks and Spearman’s ρ for all other tasks. Cell shading indicates performance rank (1–11) within each benchmark setting. Author-released GluFormer embeddings (Shanghai T2DM only) were not ranked; the days and preprocessing used by their authors could not be matched to those of the other representations. Ranks were calculated on unrounded values. Same-outcome transfer, cross-cohort prediction of HbA1c, HOMA-IR and SSPG. CGM-JEPA and X-CGM-JEPA are shown as common-corpus retrained versions (ʳ) and as original author checkpoints (ᵃ). CGMformer (masked), padding positions excluded from attention and pooling; CGMformer (released), embeddings from the released extractor, which includes padding positions. **b**, Post hoc analysis favouring foundation models (FMs), comparing the best-performing read-out for each FM, selected from four read-outs for classification and five for other tasks (including the benchmark read-out), against the benchmark read-out for the three-feature model; the read-out of each cell was selected on the target performance shown. Cell annotations indicate the performance difference (Δ) and selected read-out: PCA-3 or PCA-10, benchmark head applied to the first 3 or 10 principal components; tuned C, logistic regression with source-tuned regularization; boosting, gradient boosting; ridge or logistic, benchmark head; and kernel ridge, radial basis function kernel ridge regression. Cell colours indicate Δ divided by a display scale (2.5 AUROC percentage points for classification, 0.05 for same-outcome transfer, and 0.10 for other outcomes), truncated at ±3. Blue indicates superior FM performance and red indicates superior three-feature performance. Bold values indicate pointwise 95% confidence intervals (CIs) excluding zero. These intervals do not adjust for selecting the best displayed head. NA, embeddings unavailable. **c**, Post hoc analyses of the effects of training-set size and CGM observation duration on relative HbA1c prediction performance. Top, leave-one-cohort-out differences in Spearman’s ρ (Δρ) across training-set sizes, averaged over 13 target cohorts with weights proportional to n − 3 (n, target-cohort size) and 20 cohort-stratified subsamples per training-set size (vertical lines, ±1 SD across the subsamples; points are slightly offset horizontally). The number of labelled participants used to fit the prediction heads was varied, not the pretraining corpus. “All” denotes the full available training pool (871–1,369 participants, depending on the target cohort). Bottom, within-cohort Δρ according to the number of CGM days per participant, using the d most recent eligible days preceding HbA1c measurement and nested cross-validation in Granada (n = 451) and REPLACE-BG (n = 208). Results were pooled using weights proportional to n − 3 (n, cohort size). The two plots have different vertical scales; colours and symbols denote the same representations. **d**, Relative FM performance across sensitivity analyses and participant strata. The best-performing FM representation in each analysis or stratum, identified from the results, is shown in colour with its pointwise 95% CI. The other eight FM representations are shown in grey. Filled symbols indicate unadjusted, pointwise 95% CIs excluding zero. Open diamonds indicate the two-feature model. Dashed lines indicate the best-performing FM in the primary analysis of the setting, where one exists. “FMs ahead” denotes the number of the nine FM representations with Δ > 0. Estimates were pooled with equal weights within each condition and, for classification, across tasks, except in the inverse-variance-weighting and effective-sample-size-weighting analyses. †, pooled across all transfer directions. Random-effects analyses used Hartung–Knapp–Sidik–Jonkman 95% CIs. The type 1 diabetes and 15-min sampling strata include Shanghai T1DM (n = 11). Participant-level AUROC, mean window probability per participant; Participant-mean features, heads fitted and evaluated on participant-mean representations; Dysglycaemia only and Insulin resistance only, the six tasks of each label; HOMA-IR and SSPG only and HbA1c only, the corresponding conditions; Inputs standardized in the target cohort (or by sensor), features and embeddings standardized with the statistics of the target cohort (of each CGMacros sensor) without using outcomes; Effective-sample-size weighting, weights proportional to the harmonic mean of the source and target sample sizes; ‡, pairwise HbA1c and HOMA-IR transfers between cohorts not analysed in earlier studies of the features; §, without the 31 Shanghai T2DM participants who had a recording in the pretraining corpus of the five encoders distributed with GlucoPRISM (Pretraining participants excluded), or with only the eight cohorts outside that corpus; Hall Matsuda index as target, heads trained on HOMA-IR in CGMacros, mPRIME and Kobe and on SSPG in Stanford, evaluated against the three-point Matsuda index of Hall (post hoc); Within-fold estimator, mean of the within-fold correlations instead of the correlation of the pooled out-of-fold predictions. **e**, Cross-device rank concordance in HbA1c predictions from linear heads trained separately in each of 12 external cohorts and applied without retraining to paired, same-day Dexcom and FreeStyle Libre recordings from CGMacros (42 participants, 255 matched days). Ranks were compared using Spearman’s ρ. Points indicate estimates and horizontal lines indicate 95% CIs (native sampling of both sensors). **f**, Relationship between cross-device rank concordance in HbA1c predictions (Spearman’s ρ) and the ability to identify the CGM device from a single day of data (AUROC). Filled symbols indicate the native sampling of both sensors (coloured symbols, FM means across checkpoints; grey points, individual checkpoints; black diamond, three-feature model) and open symbols the matched sampling pattern; arrows join the two. Across the ten representations, Spearman’s ρ = −0.67 (two-sided exact permutation P = 0.039) with native sampling and −0.01 (P = 1.00) with matched sampling. Δ denotes the performance difference between the comparator and the three-feature model (Mean + SD + AC_Var). All 95% CIs were estimated by paired participant-level bootstrap resampling with source-trained heads held fixed (99,999 resamples), except the random-effects intervals of panel d (Methods). Superscripts indicate encoder provenance: ᵃ, author-released checkpoint; ʳ, common-corpus retrained version; ᵉ, author-released embeddings (GluFormer, Shanghai T2DM only). In panels c, e and f, the original CGM-JEPA and X-CGM-JEPA checkpoints and the released CGMformer extractor are drawn in a darker shade of the colour of their counterpart, with squares (and dashed lines in panel c). LOCO, leave-one-cohort-out.

**Fig. 3:**
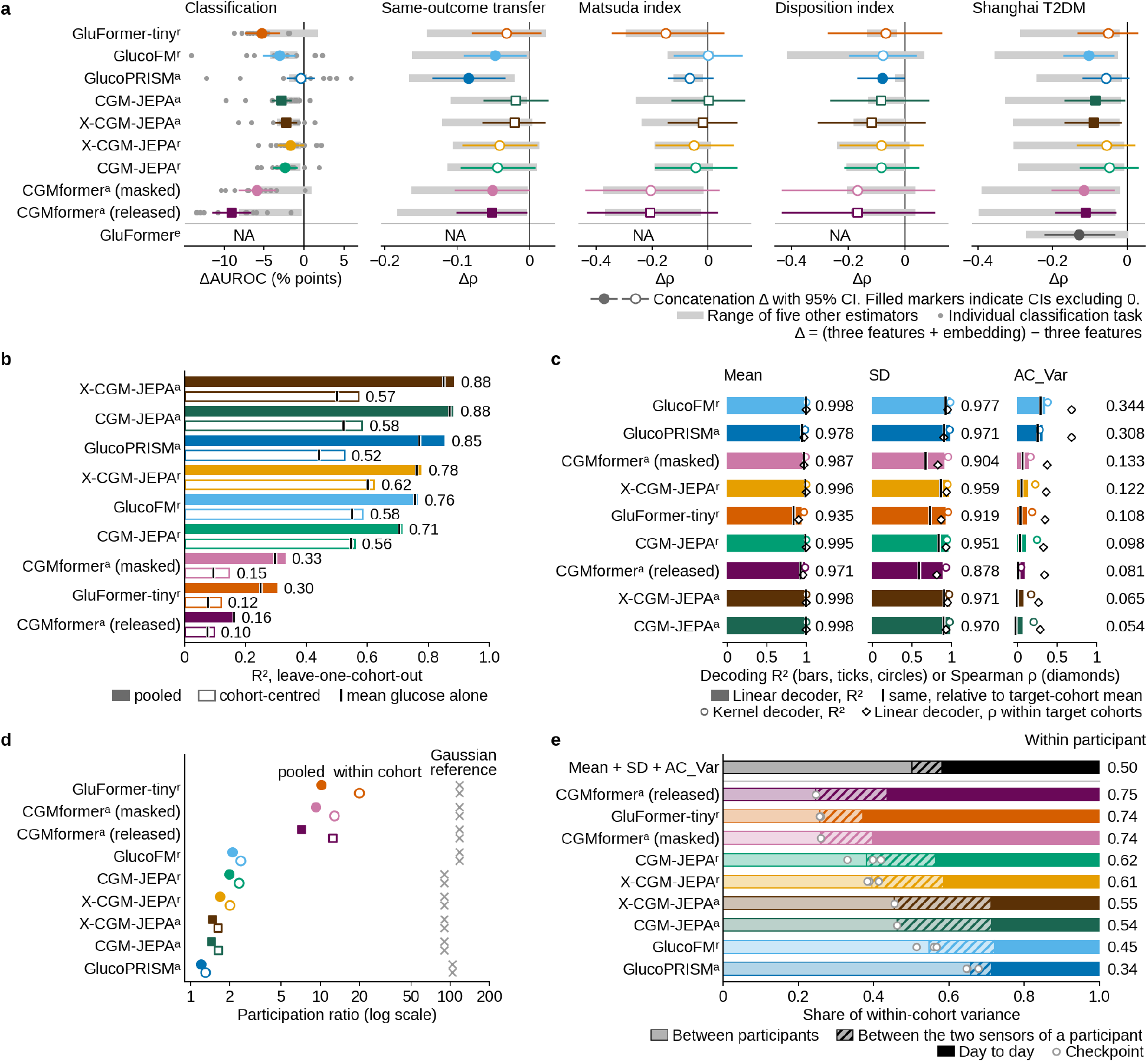
Foundation-model embeddings did not yield statistically supported gains over three-feature prediction and encoded mean glucose and glucose variability. **a**, Incremental predictive performance of foundation-model (FM) embeddings added to the three-feature model, expressed as Δ = performance of the three features plus FM embeddings minus performance of the three features alone. Markers indicate performance differences under the original concatenation protocol, with 95% confidence intervals (CIs) estimated from 99,999 paired participant-level bootstrap resamples with source-trained prediction heads held fixed. Filled markers indicate 95% CIs excluding zero, without adjustment for multiple comparisons; grey dots indicate the 12 individual classification tasks. Grey bars indicate the range of point estimates across five post hoc alternative estimators: block-specific regularization, stacking with nested second-stage cross-validation, residualized embeddings, and augmentation with the first 3 or 10 embedding principal components. Increments were calculated against the benchmark three-feature head, in which the three features were penalized, except for block-specific regularization, which is shown against an unpenalized three-feature head so that the effect of leaving the three-feature coefficients unpenalized is not counted as a contribution of the embedding. **b**, Leave-one-cohort-out predictability of FM embeddings from the three summary features (Mean, mean glucose; SD, standard deviation of glucose; AC_Var, variance of the autocorrelation function across time lags of 5–150 min), assessed using polynomial ridge regression. Predictive performance (R²; numbers beside the bars) is shown for pooled and cohort-centred analyses; ticks indicate performance using mean glucose alone. Representations are ordered by pooled R². **c**, Leave-one-cohort-out predictability of each summary feature from FM embeddings, assessed using linear ridge regression and expressed as R². Bars indicate R² relative to the source-training mean and ticks indicate R² relative to the mean of each target cohort; open circles indicate R² of the kernel decoder (source-training mean) and diamonds the Spearman correlation between decoded and actual values within target cohorts (linear decoder; mean over cohorts). Representations are ordered by their predictive performance for AC_Var. In **b** and in the bars of **c**, R² was calculated relative to the corresponding source-training mean, with prediction errors pooled across held-out cohorts, rather than relative to a single pooled or target-cohort mean (Methods); these values therefore include between-cohort differences. **d**, Effective dimensionality of FM embeddings, quantified by the participation ratio, calculated across pooled data and after removing cohort means (within cohort). Crosses indicate participation ratios of Gaussian reference embeddings of the same size (1,398 participant records; 96, 112 or 128 dimensions) with matched dimension-wise variances (equivalent to isotropic Gaussian noise after standardization). Representations are ordered by pooled participation ratio. **e**, Partition of the within-cohort variance of each representation across 24-h CGM windows into variation between participants (light), between the two sensors of a participant (hatched; CGMacros only) and from day to day within participant and sensor (dark), calculated by summing variance components across standardized dimensions; numbers give the within-participant share (hatched plus dark). The analysis included 2,022 windows from 131 participants across CGMacros, Hall and Stanford; CGMacros contributed windows from both simultaneously worn sensors. Bars indicate means across checkpoints and circles the boundary between the between-participant and within-participant parts in individual checkpoints; the top bar is the three-feature model. Superscripts indicate encoder provenance: ᵃ, author-released checkpoints; ʳ, common-corpus retrained versions; ᵉ, author-released embeddings (GluFormer, Shanghai T2DM only; NA, not available). Rows of panel a are ordered as in Fig. 2a, and numbers beside the bars of panel c give the R² of the linear decoder. CGMformer (masked), padding positions excluded from attention and pooling; CGMformer (released), released extractor. Darker shades of the colour of their counterpart and, where markers are drawn, squares indicate the original CGM-JEPA and X-CGM-JEPA checkpoints and the released CGMformer extractor.

### Cross-cohort classification of dysglycaemia and insulin resistance

We first reproduced the cross-cohort classification tasks and logistic read-out of the benchmark introduced with GlucoFM^6^ and used in the GlucoPRISM study^22^. Models were trained separately in CGMacros, Hall and Stanford and evaluated in the other two cohorts for dysglycaemia and insulin resistance, yielding 12 tasks. The performance and relative ranking of the pretrained representations were consistent with the earlier benchmark, with GlucoPRISM achieving the highest mean area under the receiver operating characteristic curve (AUROC) among FMs (**Fig. 2a**). The three-feature model nevertheless had the numerically highest overall mean AUROC of the 11 benchmark representations, at 74.9%, compared with 73.6% for GlucoPRISM. It outperformed the other eight FM representations by 5.56–11.68 percentage points (all adjusted P < 0.01; **Supplementary Tables 1, 2**). CGMformer scored 63.2% with its official extraction procedure, lower than the 67.1% reported in the original benchmark, which excluded padding positions (grid positions without a reading); with padding excluded, we reproduced the published value (67.1%). Adding AC_Var to mean glucose and SD increased mean AUROC by 2.44 percentage points (95% CI, 0.92–4.08).

### Prediction of continuous metabolic traits across cohorts

We next asked whether models trained to predict a continuous metabolic trait from CGM could predict the same trait in a cohort not used for training. We examined HbA1c (measured in all 13 cohorts), HOMA-IR (four cohorts: CGMacros, Hall, Kobe and mPRIME) and SSPG (Hall and Stanford). Ridge regression models were fitted in source cohorts and applied unchanged to a target cohort, and performance was measured as the Spearman correlation (ρ) between predicted and measured values in the target cohort. Two transfer designs were used. In pairwise transfer, a model was trained in one cohort and tested in another, for every ordered pair of cohorts (156 directions for HbA1c, 12 for HOMA-IR and two for SSPG). In leave-one-cohort-out (LOCO) transfer, a model was trained on all other cohorts combined and tested in the held-out cohort (13 target cohorts for HbA1c and four for HOMA-IR). Correlations were averaged within each of the resulting five conditions (HbA1c pairwise, HbA1c LOCO, HOMA-IR pairwise, HOMA-IR LOCO and SSPG pairwise). The three-feature model had the numerically highest mean correlation of the 11 benchmark representations (ρ = 0.436), followed by GluFormer-tiny (ρ = 0.396; **Fig. 2a**). The difference between GlucoPRISM and the three-feature model was −0.111 (95% CI, −0.168 to −0.051; adjusted P = 0.015).

The preceding analysis required the same trait in the source and target cohorts. Because insulin sensitivity is measured with different indices across studies, we next asked whether a model trained on one index could rank participants in another cohort by a different index. The target was the Matsuda index derived from a five-point oral glucose tolerance test (OGTT) in Kobe^24,25^, which was used only for evaluation. Models were trained on six cohort–outcome combinations (HOMA-IR in CGMacros, Hall and mPRIME; SSPG in Hall and Stanford; and the three-point Matsuda index in Hall), applied unchanged to Kobe participants, and scored by the correlation between predicted values and the measured Matsuda index. Because HOMA-IR and SSPG increase with insulin resistance whereas the Matsuda index increases with insulin sensitivity, predictions from models trained on HOMA-IR or SSPG were sign-reversed; this followed from the definitions of the indices and did not use Kobe outcomes. The six correlations were averaged. The three-feature model had the numerically highest mean correlation of the 11 benchmark representations (ρ = 0.288), followed by the original CGM-JEPA checkpoint (ρ = 0.287) and the two-feature model (ρ = 0.229; **Fig. 2a**). The same approach was applied to the disposition index, a composite measure of insulin secretion and sensitivity^26^: models trained in Hall were tested in Kobe and vice versa, and the two correlations were averaged. The three-feature model again had the numerically highest mean correlation of the 11 benchmark representations (ρ = 0.403).

### Prediction of clinical traits within the Shanghai T2DM cohort

Because the original GluFormer model weights were unavailable, the preceding comparisons used GluFormer-tiny, retrained at smaller scale by the GlucoPRISM team^22^. To evaluate the original model, we additionally analysed the Shanghai T2DM cohort, for which author-released GluFormer embeddings were available. Using ten repetitions of nested fivefold cross-validation, we predicted fasting and 2-h postprandial C-peptide, fasting and 2-h postprandial insulin, and diabetes duration. The three-feature model had the numerically highest mean correlation of the 11 benchmark representations across these outcomes (ρ = 0.261), followed by GluFormer-tiny (ρ = 0.201; **Fig. 2a**). Its advantage over GlucoFM was 0.135 (95% CI, 0.056–0.213; adjusted P = 0.049). Original GluFormer embeddings achieved a mean correlation of 0.129, with a difference from the three-feature model of −0.133 (95% CI, −0.226 to −0.035). Because shifts between folds can affect pooled out-of-fold ranking, as described for leave-one-out cross-validation^27^, we also averaged within-fold correlations. The three-feature mean increased from 0.261 to 0.329, GlucoFM from 0.126 to 0.239 and original GluFormer from 0.129 to 0.232.

### Alternative read-outs and sensitivity analyses showed no consistent FM advantage

To test whether the primary comparisons depended on the downstream read-out, we evaluated alternatives with hyperparameters selected using training data only. These included projection onto the first 3 or 10 principal components (PCA-3 and PCA-10); kernel ridge regression and histogram gradient boosting for continuous outcomes; and cross-validated tuning of the logistic-regression regularization parameter C for classification. For an intentionally favourable comparison for FMs, we selected the best-performing read-out for each FM and setting after examining the benchmark results, while retaining the original read-out for the three-feature model (**Fig. 2b**). Among 55 FM–setting combinations (nine FM representations in each of six comparisons, with classification scored at both the window and the participant level, plus author-released GluFormer embeddings in Shanghai T2DM), only two had higher point estimates than the three-feature model; neither difference had a 95% CI excluding zero.

We next tested whether larger training sets improved the relative performance of FM embeddings in HbA1c LOCO transfer. For each target cohort, prediction heads were fitted to 25, 50, 100, 200 or 400 participants sampled from the pooled source cohorts, using 20 cohort-stratified random draws per sample size, or to the full source pool of 871–1,369 participants. Heads were refitted for each draw and evaluated in the complete held-out cohort. This analysis varied the amount of labelled data available for training prediction heads, rather than pretraining scale or model capacity. All nine FM representations had lower weighted mean correlations than the three-feature model at every training-set size (Δρ, −0.130 to −0.017; **Fig. 2c, top**).

We also assessed the effect of recording duration on within-cohort HbA1c prediction in two T1DM cohorts with long recordings: Granada (n = 451) and REPLACE-BG (n = 208). Analyses used the 1–30 most recent eligible CGM days before each HbA1c measurement. Prediction improved with recording duration for every representation. From 1 to 30 days, the three-feature model’s correlation increased from 0.530 to 0.785 in Granada and from 0.465 to 0.770 in REPLACE-BG. The pooled increase was 0.271 for the three-feature model and 0.263–0.303 for the nine FM representations. The FM representations had lower pooled correlations than the three-feature model at every recording duration, except the original CGM-JEPA and X-CGM-JEPA checkpoints with two days (Δρ, +0.008 and +0.009), and the differences were smaller than in LOCO transfer (range, −0.038 to +0.009; **Fig. 2c, bottom**).

Sensitivity analyses assessed dependence on cohort selection, weighting, outcome selection and input standardization; the within-fold estimator of the Shanghai T2DM setting is shown with them (**Fig. 2d**). No FM achieved a higher overall mean than the three-feature model in either the classification or the same-outcome transfer benchmark under these analyses, which included, where applicable, the exclusion of Kobe, where AC_Var was developed, of Hall–Stanford transfers, of the participants and cohorts represented in the pretraining corpus and of the cohorts analysed in earlier studies of the features. Scoring per participant did not change the ranking, whereas restricting the outcomes gave a mixed picture. Among the 11 benchmark representations, the three-feature model retained the numerically highest mean for insulin-resistance classification, for combined HOMA-IR and SSPG transfer and for participant-level classification (best FM, GlucoPRISM, −1.43 percentage points). Two FM representations had marginally higher means when same-outcome transfer was restricted to HbA1c (Δρ ≤ 0.006), and GlucoPRISM was numerically higher in the dysglycaemia tasks. In pairwise HbA1c transfer, two of nine FM representations achieved higher correlations in each of the T1DM and 15-min sampling strata (both include Shanghai T1DM, n = 11), and none did so in the other strata. As an auxiliary analysis, random-effects synthesis of HbA1c LOCO differences, which gives more weight to the larger cohorts, yielded negative pooled estimates for every FM representation, overall and within each stratum, although three had higher unweighted mean LOCO correlations. With the three-point Matsuda index of Hall as an additional transfer target, the mean correlation was 0.528 for the three-feature model, 0.450 for the best FM (GlucoFM; difference, −0.078; 95% CI, −0.222 to 0.078) and 0.364 for the two-feature model.

The intervals and adjusted P values above are conditional on the fitted prediction heads. When the participants used to train the heads were also resampled and every head was refitted, including the selection of its penalty (refit bootstrap; **Supplementary Table 1**), the standard deviations of the differences from the three-feature model were 1.0–2.6 times as large at the setting level, and no refit interval (the difference ± 1.96 times this standard deviation) favoured a comparator over the three-feature model in any setting. After Holm adjustment, the differences from the three-feature model remained significant for CGM-JEPA, X-CGM-JEPA and CGMformer with its released extractor in classification, but not for GlucoFM, GluFormer-tiny, CGMformer and the original CGM-JEPA and X-CGM-JEPA checkpoints in classification, GlucoPRISM in same-outcome transfer or GlucoFM in Shanghai T2DM. For the gain from adding AC_Var to mean glucose and SD, the adjusted P values were 0.18–1.00 across the 51 primary contrasts. When the five contrasts that concern AC_Var were adjusted as a family of their own, the gain was significant with the heads held fixed in classification and same-outcome transfer (Holm-adjusted P = 0.022 and 0.031). With refitted heads, the refit interval of this gain included zero in every setting (classification, −0.11 to 5.00 percentage points), although the percentile interval of the refit differences excluded zero in classification (0.14–5.38). Together, these analyses indicate that FMs had higher point estimates for some outcomes, cohorts and strata, but that no FM advantage was consistent across evaluation choices.

### Consistency of predictions across CGM devices

We evaluated prediction consistency using 255 matched calendar days from CGMacros participants who simultaneously wore Dexcom and Libre sensors^28^. HbA1c prediction models trained separately in each of the other 12 cohorts were applied unchanged to recordings from both devices, with predictions averaged within participants. Among the 11 benchmark representations, the three-feature model yielded the numerically highest correlation between device-derived predictions (ρ = 0.884; 95% CI, 0.792–0.933), compared with 0.870 for the two-feature model and 0.447–0.753 for the FM representations (**Fig. 2e**); the 95% CIs of all nine differences from the three-feature model lay below zero. Sensor type could be predicted from a single day of data: GlucoPRISM, GlucoFM, CGMformer (both extractions) and GluFormer-tiny identified the sensor almost perfectly (AUROC 0.994–1.000), plausibly from the native sampling pattern, whereas CGM-JEPA and X-CGM-JEPA (retrained and original checkpoints, 0.87–0.88) resembled the three features (0.857). Across the ten representations (the three-feature model and nine FM representations), stronger device encoding was associated with poorer cross-device rank concordance (Spearman ρ = −0.67; P = 0.039; **Fig. 2f**), although nine of the ten points come from six FMs and are not independent (with one representation per FM, seven points, ρ = −0.86 for the retrained versions and CGMformer with padding excluded and −0.43 for the original checkpoints and the released extractor), and the association was sensitive to near-ties among AUROCs close to 1. The original CGM-JEPA and X-CGM-JEPA checkpoints did not follow it: their sensor AUROCs were similar to those of the retrained versions, but their rank concordance was lower (0.520 and 0.546 versus 0.753 and 0.749).

Because the two sensors differ in sampling interval, we repeated the analysis after reducing each Dexcom recording to the time points of the same-day Libre recording, so that both sensors had identical sampling patterns. The AUROC for sensor identification was then 0.85–0.88 for the three-feature model and six FM representations (GlucoFM, both versions of CGM-JEPA and X-CGM-JEPA, and CGMformer with its released extractor) and remained higher for CGMformer with padding excluded (0.89), GluFormer-tiny (0.92) and GlucoPRISM (0.97), and its association with cross-device rank concordance was no longer apparent (ρ = −0.01; P = 1.00). Rank concordance changed little: among the 11 benchmark representations it remained numerically highest for the three-feature model (ρ = 0.884) and was lower for every FM representation (0.388–0.767; all 95% CIs of the differences below zero).

### FM embeddings provided no statistically supported incremental predictive benefit

We assessed whether FM embeddings improved prediction when added to mean glucose, SD and AC_Var (**Fig. 3a**). Concatenating each embedding with the three features and fitting a new prediction head with a shared regularization penalty gave numerically lower mean performance in 45 of the 46 FM–benchmark combinations (nine FM representations in five settings, plus original GluFormer in Shanghai T2DM; 19 with a 95% CI below zero); the exception was the original CGM-JEPA checkpoint in Matsuda transfer (Δρ = +0.001). Because this penalty also shrinks the three-feature coefficients, potentially obscuring an incremental contribution from the embeddings, we evaluated five alternative estimators in post hoc analyses (a block-specific penalty that left the three-feature coefficients unpenalized, nested stacking, linear residualization of the embeddings, and augmentation with 3 or 10 embedding principal components). Across 185 estimator comparisons for continuous outcomes (five estimators × 37 FM–setting combinations), 19 point estimates favoured adding embeddings, but none had a 95% CI entirely above zero; 66 had a 95% CI entirely below zero. In classification, two of the 162 comparisons (six estimators × nine FM representations × three sets of tasks) had an unadjusted 95% CI above zero: GluFormer-tiny with three principal components over the 12 tasks (1.74 percentage points; 95% CI, 0.02–3.52; Holm-adjusted P = 1.00) and GlucoPRISM by concatenation in the dysglycaemia tasks (2.68 percentage points; 95% CI, 0.004–5.34; Holm-adjusted P = 1.00); 95 had one below zero (51 with Holm-adjusted P < 0.05). Under the tested approaches, FM embeddings provided no statistically supported incremental predictive benefit beyond the three features.

### Embedding variation reflected glucose level and variability

To characterize the information represented in FM embeddings, we used polynomial ridge regression with LOCO validation to predict each embedding dimension from mean glucose, SD and AC_Var (**Fig. 3b**). The three features explained 71–88% of the variance in the embeddings of GlucoPRISM, GlucoFM and both versions of CGM-JEPA and X-CGM-JEPA, with mean glucose accounting for most of the explained variation. After removing cohort-level means, the three features still explained 52–62% of the variance in these six representations. By comparison, the three features explained 30% of the variance in GluFormer-tiny and 33% and 16% in CGMformer with padding excluded and with its released extractor, respectively.

We next examined whether the three features could be recovered directly from FM embeddings. Linear decoders recovered mean glucose (R² ≥ 0.93) and SD (R² = 0.878–0.977) accurately from every embedding, whereas recovery of AC_Var was less accurate (R² = 0.054–0.344; **Fig. 3c**). A nonlinear kernel decoder yielded R² values of 0.040–0.378 for AC_Var. Relative to the mean of each target cohort, which excludes between-cohort differences, the linear decoder yielded R² values of 0.83–0.99 for mean glucose, 0.59–0.92 for SD and −0.02 to 0.29 for AC_Var. Decoded and actual AC_Var values were nevertheless correlated within target cohorts (mean Spearman ρ, 0.26–0.68), so AC_Var was partly but not accurately represented. AC_Var remained less well recovered than mean glucose and SD when each 24-h window was decoded from its own embedding (ρ, 0.31–0.69 versus 0.87–1.00 and 0.79–0.95) and when decoders were trained within cohorts (0.26–0.72 versus 0.95–1.00 and 0.84–0.98), so this was not explained by its day-to-day variability or by cohort shift. Recovery of mean glucose and SD is expected for GlucoPRISM, which is pretrained to predict summary metrics, and for GlucoFM, which receives patch means and SDs as inputs, but it was also seen for the other FMs. The first principal component of every embedding was strongly correlated with mean glucose (Spearman ρ = 0.88–0.98), except for CGMformer with its released extractor (0.64). This component explained 66–91% of the variance in GlucoPRISM, GlucoFM and both versions of CGM-JEPA and X-CGM-JEPA, compared with 25% in GluFormer-tiny and 25% and 30% in CGMformer with padding excluded and with its released extractor, respectively. Glucose level was therefore a major source of variation in the standardized embeddings, whereas AC_Var was less readily recovered with the tested decoders.

We next quantified the distribution of embedding variance using the participation ratio, a measure of effective dimensionality^29^ (**Fig. 3d**). GlucoPRISM, GlucoFM and both versions of CGM-JEPA and X-CGM-JEPA had participation ratios of 1.2–2.1, consistent with variance concentrated in a small number of directions, compared with approximately 90–117 expected for isotropic Gaussian noise of the same size. GluFormer-tiny and CGMformer had higher participation ratios, at 10.2 for GluFormer-tiny and 9.2 and 7.1 for CGMformer with padding excluded and with its released extractor, respectively. Of note, the participation ratio describes how variance is concentrated across directions, not how many dimensions carry predictive information. To characterize this additional variation, we partitioned the within-cohort variance of each standardized representation into between-participant and within-participant components using 2,022 daily CGM windows from 131 participants in the classification cohorts (**Fig. 3e**). Within-participant variation accounted for 0.74 of the variance in GluFormer-tiny and 0.74 and 0.75 in CGMformer (padding excluded and released extractor), compared with 0.34–0.62 in the other six embeddings and 0.50 in the three features. Because CGMacros participants wore two sensors, this within-participant component includes differences between sensors. When these were separated, differences between sensors accounted for 0.06–0.26 of the within-cohort variance of the embeddings (0.08 for the three features). Day-to-day variation within participant and sensor accounted for 0.63 in GluFormer-tiny and 0.60 and 0.56 in CGMformer, compared with 0.28–0.44 in the other six embeddings and 0.42 in the three features. Thus, a greater proportion of variance in GluFormer-tiny and CGMformer reflected differences among recordings from the same individual, even when differences between sensors were set aside.

## Discussion

Across 13 cohorts from five countries, a model using only three interpretable CGM features (mean glucose, SD and AC_Var) had the numerically highest mean performance among the 11 benchmark representations in all five benchmark settings. None of the evaluated frozen FM representations demonstrated a statistically supported advantage at the benchmark-setting level. Importantly, the classification results were obtained using the same tasks and logistic read-out as the earlier benchmark, in which relative advantages among FM representations had been reported. One possible explanation is that glucose trajectories provide limited information about underlying physiological states. Glucose homeostasis is governed by multiple interacting regulatory processes, and compensatory mechanisms can produce similar glucose profiles despite distinct physiological states^15,16^. A further possible explanation is control-theoretic: glucose homeostasis has been described by the relation *F* = ***K*** · ***G***, which links total glucose input (*F*) to a three-component vector describing the glucose response (***G***; the area under the glucose curve above baseline, its temporal distortion and its amplitude, which correspond conceptually to mean glucose, temporal autocorrelation and variability) through proportional–integral–derivative-like regulatory capacities (***K***)^13^. Individual differences in ***K*** may thus contribute to between-person variation along these three dimensions. More complex representations of glucose trajectories may therefore have limited ability to distinguish physiological differences that are only weakly reflected in the observed signal. Nevertheless, our findings do not establish a fundamental limit on the information available from CGM or rule out additional predictive value from nonlinear interactions, transient dynamics or context-dependent patterns.

Under free-living conditions, glucose trajectories are also influenced by diet, physical activity and other exposures^30,31^. Inferring these influences from short monitoring periods is challenging because responses to similar exposures can vary within individuals^32^, and monitoring itself may alter behaviour^33^. Moreover, associations between individual exposures and longer-term clinical outcomes are often modest and context-dependent^34^. Many of these exposures can also be measured directly and incorporated alongside CGM features. Given that individual glucose trajectories can be largely approximated by three dimensions corresponding to mean glucose, SD and AC_Var, higher-dimensional representations derived from glucose alone may have limited capacity to capture additional information, particularly information beyond that obtainable through direct measurement of these exposures. This may partly explain the strong performance of the three-feature model. Whether indirect signatures of these exposures in glucose trajectories provide incremental predictive value beyond their direct measurement remains to be determined.

Embedding analyses showed that mean glucose and SD were readily recovered from all nine FM representations, and the three features explained most embedding variance in six of them. AC_Var was less readily recovered with the tested linear and nonlinear decoders, and it is not among the standardized CGM metrics recommended for clinical reporting. Adding AC_Var to mean glucose and SD increased mean performance in all five settings. Comparisons with the two-feature model yielded nominally significant gains in classification, the same-outcome transfer benchmark and the Shanghai T2DM analysis. These findings motivate testing whether preserving temporal information during representation learning improves prediction, and whether other waveform characteristics provide reproducible gains beyond established summaries.

This study has several limitations. Four of the six FMs (CGM-JEPA, X-CGM-JEPA, GluFormer-tiny and GlucoFM) were evaluated as common-corpus retrained versions released by the GlucoPRISM team^22^; original checkpoints could be added only for CGM-JEPA and X-CGM-JEPA. However, the GlucoPRISM team includes authors of the original models, and GlucoPRISM is the most recently reported study among them. The use of the retrained versions was intentional, as our primary aim was to introduce an interpretable baseline into an established FM benchmark while preserving its released representations and evaluation protocol. Although this limits the fidelity of our comparisons to the published models, particularly GluFormer, whose original corpus was much larger^4^, it also reflects a limitation of the original studies of GluFormer and GlucoFM, which did not make their pretrained weights publicly available, thereby preventing independent researchers from directly reusing and evaluating these models. Whether a larger pretraining corpus would change the classification results is uncertain. However, in an analysis reported in the GlucoPRISM study^22^, GlucoPRISM and GlucoFM were pretrained from scratch on nested subsets of 500–8,000 participants from the Human Phenotype Project and evaluated on the same 12 cross-cohort classification tasks. Mean AUROC did not increase with corpus size, remaining near 73.3% for GlucoPRISM and declining from 72.3% to 70.1% for GlucoFM, compared with 74.9% for the three-feature model here. In addition, five GlucoPRISM-distributed encoders had been pretrained on unlabelled data from cohorts included in the evaluation; such exposure might be expected to favour the FMs, although its effect on transfer performance is uncertain. Excluding the participants and cohorts represented in the pretraining corpus did not bring the setting mean of any FM above that of the three-feature model. The published GluFormer could be evaluated only using author-released embeddings from a single cohort, whereas CGMformer required substantial input padding for recordings obtained with 15-minute sampling intervals, potentially affecting comparability. Further optimization of downstream prediction models or task-specific fine-tuning of the encoders may improve FM performance beyond that observed here. The lead of the three-feature model also does not show that FM representations contain less information about metabolic phenotypes. In four of the five settings, and in most pairwise transfers of the remaining one, prediction heads were fitted to data from fewer than 100 participants, whereas the embeddings had 96–1,024 dimensions. A three-dimensional representation may thus have been favoured by the ratio of labelled participants to dimensions rather than by its information content, and differences from the three-feature model were smaller with some alternative read-outs (**Fig. 2b**). When the amount of labelled data was varied, the weighted mean correlations of FM representations remained below that of the three-feature model at every training-set size, but this could be tested only for HbA1c (**Fig. 2c**). We did not attempt to separate this explanation from those considered above. Our conclusions therefore concern frozen representations under the evaluated benchmarking protocols. These protocols were nevertheless modelled on the earlier FM benchmark, whose tasks, frozen encoders and logistic read-out were retained for classification and whose combination of frozen encoders and linear read-outs was extended to the other outcomes. The present data thus support a limited statement: in evaluations of this kind, FM representations have not been shown to predict metabolic phenotypes consistently better than the three features. They establish neither a general superiority of the three features nor that FM representations cannot exceed them under other conditions, such as larger labelled cohorts or other outcomes. Several cohorts were small or had short monitoring periods, and laboratory measurements were not always contemporaneous with CGM. We retained the outcome definitions used in earlier FM benchmarks to support direct comparison^22^, but variation in definitions of dysglycaemia and insulin resistance limits cross-cohort comparability. Incomplete demographic data constrained assessment of generalizability, and treatment, disease status, sensor and cohort effects could not be fully separated. Embeddings also reflected device-related and within-participant variation, but their contributions to differences in predictive performance remain uncertain. We excluded age, sex, body mass index and other conventional covariates to isolate CGM-derived predictive information. This design does not establish whether either FM embeddings or the three features improve prediction beyond standard clinical predictors. Most outcomes described existing metabolic phenotypes, and the benchmark assessed discrimination and ranking rather than calibration or clinical decision benefit. Although HbA1c-related tasks may favour mean glucose, the lead of the three-feature model was not driven by HbA1c alone: in same-outcome transfer it was particularly apparent in the HOMA-IR conditions, and the model also had the numerically highest mean among the 11 benchmark representations in the Matsuda-index and disposition-index settings. Nevertheless, these physiological evaluations involved smaller cohorts and heterogeneous reference measures, and future studies should extend the benchmark to larger independent cohorts, prospective clinical outcomes and treatment-response prediction. Averaging daily representations may also have obscured patterns associated with episodic exposures or longer-term changes in glucose regulation.

In conclusion, the evaluated frozen CGM FM representations did not consistently outperform, or provide statistically supported incremental predictive value beyond, three simple and interpretable glucose features across diverse clinical prediction tasks. These findings establish a strong benchmark against which future CGM representation-learning approaches should be evaluated, while raising the possibility that physiological and behavioural information recoverable from glucose alone constrains their incremental value. Nevertheless, improvements observed in selected settings suggest that clinically relevant information may remain incompletely captured by conventional features. Establishing which aspects of glucose dynamics underlie these gains, whether they generalize across populations and devices, and whether they provide information beyond directly measured physiological and behavioural factors will be essential for identifying novel glycaemic biomarkers and translating CGM-based representation learning into clinical practice.

## Methods

### Study design and ethical approval

We conducted a retrospective benchmark using 13 published CGM cohorts. We compared a two-feature representation comprising mean glucose and SD, a three-feature representation additionally including AC_Var, and nine sets of embeddings from six FMs: GlucoPRISM, GlucoFM and GluFormer-tiny (one set each), CGM-JEPA and X-CGM-JEPA (each as a common-corpus retrained version and as the original author checkpoint) and CGMformer (two extraction procedures). Other conventional CGM-derived metrics, such as the mean amplitude of glycaemic excursions (MAGE), time in range (TIR) and the average daily risk range (ADRR), were not evaluated separately because previous studies suggest that their information is largely captured by mean glucose and SD^19,20^ and comparisons of these commonly used metrics with foundation models have already been reported. The feature-based comparators were therefore limited to the two-feature and three-feature representations (Mean + SD and Mean + SD + AC_Var). The cohorts included participants without diagnosed diabetes and individuals with type 1 diabetes mellitus (T1DM) or type 2 diabetes mellitus (T2DM). Author-released embeddings from the original GluFormer were evaluated separately in Shanghai T2DM because its original weights were unavailable. All source studies reported ethical approval and informed consent of the participants. Approvals were obtained from the following bodies: CGMacros, Advarra Institutional Review Board (Pro00049227; NCT04991142)^28^; Hall, Stanford Institutional Review Board (37141)^35^; Stanford, Stanford University School of Medicine Human Research Protection Office (43883; NCT03919877)^36^; Kobe, Kobe University Hospital (1834)^24^; Colás, Hospital Universitario de Móstoles^37^; T1DiabetesGranada, the Granada biomedical research ethics committee (K134665CRL; 0698-N-21)^38^; Shanghai T1DM and T2DM, Shanghai East Hospital and Shanghai Fourth People’s Hospital^39^; HUPA-UCM, Hospital Universitario Príncipe de Asturias (EC/11/2018)^40^; REPLACE-BG, the participating institutional review boards (NCT02258373)^41^; BIG IDEAs, Duke University Health System (Pro00101398)^42^; mPRIME, the ethics committee of the Faculty of Medicine, Goethe University Frankfurt (20-767; DRKS00022774)^43^; and AZT1D, Mayo Clinic (23-003065)^44^.

### Study population

The assembled dataset comprised 1,398 participant records that met the cohort-specific CGM and linkage criteria. Sixteen lacked all main outcomes: seven in Colás, one in Shanghai T1DM and eight in Shanghai T2DM. The remaining 1,382 records contributed to at least one outcome analysis; all 1,398 were used in the analyses of embedding structure. Participants with missing outcomes were excluded only from analyses requiring those outcomes. Cohorts were assembled from available CGM datasets with clinical outcomes and existing benchmark inputs; selection was not based on a systematic survey of all eligible cohorts.

#### CGMacros

The cohort included 45 protocol completers aged 18–69 years, with a body mass index (BMI) of 21–49 kg m⁻²: 15 with normoglycaemia, 16 with prediabetes and 14 with T2DM. The source protocol permitted metformin in participants with T2DM but excluded other oral glucose-lowering agents, injectable GLP-1 receptor agonists and insulin. Day-1 assessments included HbA1c, fasting glucose and insulin, lipids, anthropometry and demographics^28^. All participants contributed HbA1c and homeostasis model assessment of insulin resistance (HOMA-IR), together with 838 windows from simultaneous blinded FreeStyle Libre Pro recordings at 15-min intervals and Dexcom G6 Pro recordings at 5-min intervals.

#### Hall

The cohort included 57 adults aged 25–76 years without previously diagnosed diabetes. Testing identified five with diabetes, 14 with prediabetes and 38 with normoglycaemia. Source-study exclusions included major organ disease, chronic inflammatory disease, malignancy, uncontrolled hypertension, eating disorders, bariatric surgery, use of weight-loss or glucose-raising medication, and recent unstable weight. Participants underwent blinded Dexcom G4 monitoring at 5-min intervals^35^. HbA1c, HOMA-IR and steady-state plasma glucose (SSPG) were available for 55, 53 and 42 participants, respectively.

#### Stanford

Eligible adults were aged 30–70 years and had a BMI of 23–40 kg m⁻². Exclusions included known diabetes, fasting glucose ≥126 mg dL⁻¹, major organ or chronic inflammatory disease, uncontrolled hypertension, malignancy, drugs affecting glucose or insulin sensitivity, haematocrit <30%, elevated creatinine and alanine aminotransferase >2 times the upper reference limit. Of 36 initially enrolled participants, 32 completed metabolic testing; a separate validation group included 24 participants. Assessments comprised a 75-g oral glucose tolerance test (OGTT), insulin-suppression testing and HbA1c, with two home OGTTs during a 10-day Dexcom G6 Pro session. Matching 56 CGM identifiers to 44 clinical identifiers yielded 29 participants for analysis.

#### Kobe

Adults aged over 20 years without diagnosed diabetes were recruited between January 2016 and March 2018. Exclusions included drugs affecting glucose metabolism, including steroids or β-blockers; psychiatric disease; pregnancy or lactation; and investigator-assessed unsuitability. Of 70 enrolled participants, six were excluded because of β-blocker use (one), missing CGM data (two), protocol deviations (two) or missing OGTT or clamp data (one). The remaining 64 participants contributed 192 Medtronic iPro windows and measurements of HbA1c, HOMA-IR, the Matsuda index and clamp-derived disposition index. The sensor was fitted after the OGTT. The analysed 72-h period began the day after insertion and ended before clamp testing. Calibration used at least three fingerstick measurements per day.

#### Colás

The source study recruited 208 adults aged 18–85 years with essential hypertension between January 2012 and May 2015. Participants had no known diabetes and were not receiving antidiabetic treatment. Eligible MiniMed iPro recordings at 5-min intervals were available for 205 participants, including 198 with HbA1c measurements.

#### T1DiabetesGranada

The dataset contained CGM and routine clinical records from 736 people with T1DM selected for Libre use at one clinic between 6 January 2018 and 21 March 2022. Recordings were obtained predominantly with Libre 2, with some first-generation Libre recordings, at 15-min intervals. Among 723 participants with biochemistry data and 720 with HbA1c measurements, 509 had a recorded first eligible HbA1c time point and two qualifying calendar days within the preceding 30 days.

#### Shanghai T1DM and T2DM

These cohorts originated from DiaDRIL, with recruitment at Shanghai East Hospital between September 2019 and March 2021 and Shanghai Fourth People’s Hospital between June and November 2021. Eligibility required age >18 years, fulfilment of diabetes criteria, informed consent and at least 3 days of CGM. Exclusions included alcohol or drug abuse, inability to comply with study procedures and investigator judgement. Libre H sensors recorded glucose every 15 min for up to 14 days. The outcomes used for within-cohort analyses were fasting C-peptide (n = 60), 2-h postprandial C-peptide (n = 48), fasting insulin (n = 61), 2-h postprandial insulin (n = 48) and diabetes duration (n = 61). For nested CV we used the earliest labelled downstream session per participant and required an exact match to an author-released embedding. We excluded participants with any session in the reconstructed GlucoPRISM pretraining set, which comprised the sessions without a complete clinical profile as defined by the labels of that benchmark (hypoglycaemia status, fasting insulin and glucose for HOMA-IR, and a lipid measurement), irrespective of HbA1c. This subset of 61 participants differs from the 92 labelled participants used for HbA1c transfer, of whom 31 matched a pretraining session; excluding these 31 participants from HbA1c transfer was evaluated as a sensitivity analysis. Insulin and C-peptide concentrations were used as measured clinical traits. The source study obtained laboratory measurements from medical records within six months before or after CGM.

#### HUPA-UCM

The cohort included 25 people with T1DM receiving insulin injections or pump therapy, with at least 14 days of Libre monitoring at 15-min intervals, Fitbit Ionic data, meal records and insulin-dose records. No additional recruitment criteria were imposed. Two participants lacked two eligible recording days, leaving 23 for analysis.

#### REPLACE-BG

This 26-week, 14-centre randomized trial required a clinical diagnosis of T1DM, age ≥18 years, diabetes duration ≥1 year, HbA1c ≤9.0%, pump use for ≥3 months and the ability to follow study procedures. The protocol specified 20 exclusions, including severe hypoglycaemia within the preceding 12 months, hypoglycaemia unawareness, recurrent ketoacidosis, recent cardiovascular events, estimated glomerular filtration rate <30 mL min⁻¹ per 1.73 m^2^, pregnancy and failure to meet run-in requirements. Of 295 consenting participants, 276 entered run-in and 226 were randomized^41^. All randomized participants contributed to the benchmark, providing 452 Dexcom G4 Platinum windows at 5-min intervals. We selected the earliest HbA1c test day with two consecutive eligible CGM days.

#### BIG IDEAs

The cohort included 16 adults aged 35–65 years with HbA1c of 5.2–6.4% who were not taking diabetes medication. Additional exclusions included cancer, chronic obstructive pulmonary disease, cardiovascular disease and food allergy. Participants contributed day-0 HbA1c and their first two eligible Dexcom G6 windows at 5-min intervals.

#### mPRIME

Eligibility required age >18 years. Exclusions included T1DM or gestational diabetes, diabetes medication, insulin or glucocorticoid use, specified psychiatric or neurological disorders, pregnancy, uncorrectable visual impairment and recent weight-loss treatment. Fasting measurements accompanied approximately 1 week of Libre Pro IQ monitoring at 15-min intervals. Among 118 publicly available baseline records, six lacked CGM data, 16 lacked reconstructable dates or times and nine lacked an eligible 48-h period.

#### AZT1D

The cohort included 25 adults with T1DM using Control-IQ automated insulin delivery and Dexcom G6 Pro monitoring. There were 13 women and 12 men, aged 27–80 years, with HbA1c of 5.0–8.2%.

### Clinical measures and outcome definitions

HbA1c was analysed as a continuous outcome in percentage units. Values reported in International Federation of Clinical Chemistry and Laboratory Medicine units in the Shanghai cohorts were converted using the following equation: HbA1c (%) = 0.09148 × HbA1c (mmol mol⁻¹) + 2.152. HOMA-IR was calculated^45^ in CGMacros, Hall, Kobe and mPRIME as fasting glucose (mg dL⁻¹) multiplied by fasting insulin (µU mL⁻¹), divided by 405. Dysglycaemia was defined as HbA1c ≥5.7% in CGMacros and Stanford, and by the supplied prediabetes or diabetes diagnosis in Hall. Insulin resistance was defined as HOMA-IR >2.9 in CGMacros and SSPG >120 mg dL⁻¹ in Hall. Stanford used the source-provided sspg_2_classes labels, with insulin resistance coded as 1 and insulin sensitivity as 0, retaining 13 insulin-resistant and 16 insulin-sensitive participants. These cohort-specific definitions were retained to reproduce the GlucoPRISM benchmark and support direct comparison with its reported results. SSPG followed the source-study definitions: the mean of glucose measurements obtained every 10 min at 150–180 min during Hall’s 180-min octreotide–insulin–glucose infusion, and at 210–240 min during Stanford’s 240-min test.

Hall’s three-point Matsuda index was 10,000/√(G₀I₀ × Ḡ × Ī), using glucose (G) and insulin (I) at 0, 30 and 120 min of a 75-g OGTT and their arithmetic means. The insulinogenic index was (I₃₀ − I₀)/(G₃₀ − G₀); its product with Matsuda₃ defined the disposition index (DI). In Kobe, the 75-g OGTT included measurements at 0, 30, 60, 90 and 120 min. Within 7 days, participants underwent a 90-min hyperglycaemic clamp, with a glucose bolus of 9,622 mg m⁻² administered within 15 min and a target glucose concentration of 200 mg dL⁻¹. After a 10-min interval, a 120-min hyperinsulinaemic–euglycaemic clamp infused regular insulin at 40 mU m⁻² min⁻¹, targeting a serum insulin concentration of 100 µU mL⁻¹. Clamp-derived DI was the incremental insulin area under the curve during the first 10 min of hyperglycaemia multiplied by insulin sensitivity. Insulin sensitivity was calculated as 100 times the mean glucose infusion rate during the final 30 min (mg kg⁻¹ min⁻¹), divided by the product of terminal glucose (mg dL⁻¹) and insulin (µU mL⁻¹). Matsuda₅ used glucose and insulin means across all five OGTT time points. The source study reported similar performance for predicting clamp-derived DI from CGM SD and AC_Var or from oral DI.

### CGM preprocessing and summary features

CGMacros and Hall used blinded sensors; Kobe, Colás and mPRIME used professional systems (iPro and Libre Pro IQ) that store readings for retrospective download; blinding was not documented for the Stanford recordings analysed. All source files report glucose in mg dL⁻¹. CGMacros was distributed after linear interpolation to 1-min cadence. Putative native observations were recovered from changes in the piecewise-linear slope, with indistinguishable points within straight segments treated as interpolated. Daily 24-h windows followed the readers of the earlier benchmark. For CGMacros, Hall, Stanford, Colás, Shanghai T1DM/T2DM, HUPA-UCM, BIG IDEAs and REPLACE-BG, recordings were split at gaps >60 min and each segment was divided, from its first reading, into consecutive complete 24-h windows; the incomplete remainder of a segment and segments shorter than 24 h were discarded, as were windows with <50% of the readings achievable at the native sampling interval (one window). Granada used calendar days with ≥80% of expected readings and no missing run >30 min, and Kobe used its 72-h recordings. Sensor-reported out-of-range values were treated as missing in Hall and Stanford; in REPLACE-BG, the exported values 39 and 401 mg dL⁻¹, which presumably mark readings outside the reporting range of the sensor (40–400 mg dL⁻¹), were used as such (0.36% of the analysed readings). mPRIME excluded 24,781 rows lacking relative day/time. AZT1D removed exact duplicates and averaged simultaneous differing values; in both cohorts, the earliest 48-h period with ≥80% of expected readings per day and no missing run >30 min was selected. Before feature calculation, missing values were linearly interpolated and 15-min recordings were linearly resampled to a common 5-min grid (288 values per day). Thus, lags 1–30 corresponded to 5–150 min in every cohort. This lag range was taken unchanged from the original definition of AC_Var and was not tuned in the present study; in that study, the association of AC_Var with the disposition index was stable for upper lags of about 125–250 min and had the opposite sign for short lag ranges. Linear resampling slightly lowers the SD and smooths the short-lag autocorrelations of 15-min recordings: when 15-min sampling was emulated in the seven cohorts recorded at 5 min by keeping every third reading and resampling as for 15-min sensors (2,291 windows from 622 participants), SD changed by a median of −1.3% and AC_Var by +2.5%, and the ranking of participants was almost unchanged (rank correlation ≥ 0.998 across all participants and ≥ 0.991 within cohorts). The analysed readings ranged from 39 to 500 mg dL⁻¹; the other range limits of the readers (40 or 400 mg dL⁻¹ for out-of-range flags in BIG IDEAs, 20–600 mg dL⁻¹ in mPRIME and AZT1D, and clipping to 40–500 mg dL⁻¹ in Kobe, mPRIME and AZT1D) changed none of them. Comparisons with FMs used the same underlying recordings under the stated preprocessing procedures. CGM-JEPA, X-CGM-JEPA and GluFormer-tiny used dense interpolated inputs; GlucoFM, GlucoPRISM and CGMformer retained observation masks according to their released procedures. For continuous outcomes using daily inputs, features and embeddings were averaged within participant (in CGMacros over the windows of both sensors) before head fitting and evaluation. Classification retained windows and both CGMacros sensors, with all windows from a participant clustered for inference. For each dense window x₁, …, xₙ, mean glucose was x̅, SD was the sample SD (denominator n − 1), and AC_Var was the sample variance of autocorrelations at lags 1–30 (5–150 min): 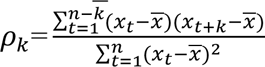, k = 1, …, 30; 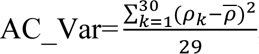, where ρ̅ is the mean of ρ₁, …, ρ₃₀ and ρₖ is calculated without n − k normalization. Unlike the original whole-recording definition, AC_Var was calculated within each 24-h window and averaged across days, to match the daily windows from which FM embeddings were extracted.

### Foundation models and embedding extraction

The GlucoPRISM repository supplied original GlucoPRISM checkpoints and common-corpus retrained versions of GlucoFM, CGM-JEPA, X-CGM-JEPA and GluFormer-tiny^22^. The release team includes original-model authors. Heads were fitted separately for seeds 0–2, and performance metrics were averaged across checkpoints. CGMformer used one author checkpoint. The five repository encoders were pretrained without outcome labels on 10,952 daily windows from 514 participants according to the GlucoPRISM authors (all REPLACE-BG, Colás and BIG IDEAs participants and the Stanford and Shanghai T2DM participants without complete clinical profiles, that is, lacking at least one of the labels used in that benchmark’s own evaluation tasks; for Shanghai T2DM these labels did not include HbA1c; about 83% of the windows came from REPLACE-BG). CGMacros and Hall recordings were not part of the corpus, although paired CGMacros sensor windows were used to fit GlucoPRISM’s sensor-shift augmentation^22^. By this definition, the 29 Stanford participants analysed here, all of whom had complete profiles, were not part of the corpus, whereas 31 of the 92 Shanghai T2DM participants analysed for HbA1c were.

For CGM-JEPA and X-CGM-JEPA, we evaluated both the original pretrained weights and the common-corpus versions used in the earlier benchmark. The latter were pretrained on the same, larger corpus of 514 participants, compared with 228 participants for the original models. For each model, the original checkpoint was loaded into the encoder implementation of the retrained version. Following the evaluation procedure of the original study, input glucose values were standardized using the mean and SD of the original pretraining data. Among participants with available windows, 22 of 29 in the Stanford cohort and at least 203 of 205 in the Colás cohort had been included in the original pretraining corpus. Embeddings were extracted with the procedures of the GlucoPRISM release (for its five encoders and for the original CGM-JEPA and X-CGM-JEPA checkpoints loaded into them) and of the CGMformer repository, apart from the padding-excluded CGMformer extraction described below. For GlucoPRISM, the trait and state representations were concatenated to obtain 112-dimensional embeddings. GlucoPRISM incorporated conventional CGM metric prediction and pooling based on the mean and SD of token representations. For GlucoFM, the 24 patch tokens from the online branch were averaged to obtain 128-dimensional embeddings. For CGM-JEPA and X-CGM-JEPA, the encoder outputs were mean-pooled to obtain 96-dimensional embeddings. Auxiliary time inputs were set to zero, consistent with the released extraction procedure and the original study, in which time features were described as optional and disabled by default. For GluFormer-tiny, the final hidden states were max-pooled over non-padding tokens to obtain 128-dimensional embeddings. Its tokenizer used 460 glucose bins spanning 40–500 mg dL⁻¹. For CGMformer, we used checkpoint-30000 with the original architecture and tokenizer (four transformer layers, eight attention heads, a hidden size of 128, 289 sequence positions and a vocabulary of 266 tokens). We evaluated two embedding extraction procedures that differed in their treatment of padding. In the first, padding positions were excluded from attention, consistent with CGMformer pretraining, and from mean pooling, consistent with the earlier benchmark. Although our implementation differed from that of the earlier benchmark in other respects, results for individual tasks were within 0.9 percentage points of the published values. In the second, we used the released embedding extractor without modification. This procedure treats all sequence positions as valid in attention and averages the final hidden states across all positions, including classification and padding tokens. At a sampling interval of 15 min, approximately 67% of grid positions corresponded to padding. Both CGMformer extraction procedures used the original tokenizer, which clipped glucose values to the range of 39–301 mg dL⁻¹. In the T1DM cohorts, this clipping affected up to 3.9% of glucose readings and 33% of daily windows. As a sensitivity analysis, we applied the same clipping to the inputs used to compute the three features. The resulting changes in mean performance across settings were no greater than 0.0005 (in AUROC percentage points or ρ). For the Shanghai T2DM cohort, we used the 1,024-dimensional session-level GluFormer embeddings released by the original authors. These embeddings corresponded to the same session used for the other representations. However, we could not match the specific recording days or preprocessing procedures used to generate the released embeddings. For the other representations, session-level representations were obtained by averaging those extracted from 2–13 complete daily windows within the corresponding session. According to the respective publications, CGMformer was pretrained on CGM data from a Chinese multicentre study and clinical practice, whereas the original GluFormer was pretrained on data from the Human Phenotype Project. CGM-LSM^46^ was not evaluated because model weights were unavailable.

### Prediction heads and evaluation settings

Classification used six directed CGMacros–Hall–Stanford transfers for each of two outcomes (12 tasks)^22^. Our cross-cohort classification analysis retained the transfer tasks, frozen encoders and logistic read-out of the GlucoPRISM benchmark, introducing the three-feature model as an additional comparator under the same evaluation framework. Standardized source-window representations were fitted with L2 logistic regression (C = 1, lbfgs, unpenalized intercept, 1,000 maximum iterations, tolerance 10⁻⁴, random_state = 0, no class weighting); all 126 benchmark heads converged within 156 iterations. Window-level area under the receiver operating characteristic curve (AUROC, %) was calculated over eligible target windows, then averaged over checkpoints and equally across tasks. The mean weights tasks equally, while window AUROC within a task gives participants with more windows greater influence. Participant-level sensitivities evaluated this weighting.

Continuous outcomes used source-only ridge regression, with natural-log-transformed positive finite HOMA-IR, SSPG, Matsuda and DI, and untransformed HbA1c. Features were median-imputed and standardized within training folds, retaining entirely missing columns; outcomes were not imputed and intercepts were unpenalized. The objective was squared error + α times squared standardized-coefficient norm. The 17 half-decade penalties from 10⁻³ to 10⁵ were selected by participant-grouped fivefold validation for single-source training or leave-one-source-cohort-out validation for pooled training. Selection minimized pooled validation sum of squared errors (SSE), resolving ties in grid order, before refitting all source data. Selected penalties lay inside the grid for almost all transfer heads; in Shanghai T2DM the largest penalty was selected mainly for fasting insulin, an outcome that no representation predicted.

Pairwise transfer trained on one cohort and evaluated another; pooled LOCO transfer held out each target. HbA1c yielded 156 pairwise directions/13 LOCO targets; HOMA-IR, 12 directions/four targets; SSPG, two directions. Target Spearman correlations (ρ) were averaged over checkpoints, then equally over directions/targets. The same-outcome setting equally weighted HbA1c pairwise/LOCO, HOMA-IR pairwise/LOCO and SSPG pairwise means, so that the 156 HbA1c directions did not dominate the setting mean. Transfer to Kobe’s five-point Matsuda index equally averaged six source–outcome contexts: CGMacros HOMA-IR; Hall HOMA-IR, SSPG and three-point Matsuda; Stanford SSPG; and mPRIME HOMA-IR. Resistance predictions were sign-reversed by definition. DI transfer equally averaged Hall DI → Kobe clamp DI and the reverse direction. The clamp supplied reference first-phase secretion and sensitivity measurements. In a post hoc analysis, the three-point Matsuda index of Hall served as an additional target for heads trained on HOMA-IR in CGMacros, mPRIME and Kobe and on SSPG in Stanford; the four correlations were averaged.

The Shanghai T2DM analysis compared the 11 benchmark representations and author-released original GluFormer embeddings in 61 participants using ten repetitions of nested fivefold cross-validation. Inner folds were independently shuffled. Ridge penalties were selected by minimizing mean inner-fold mean squared error (MSE), with imputation and standardization fitted within training folds. For each checkpoint and repetition, ρ was calculated from pooled outer-fold predictions. Correlations were then averaged equally across checkpoints, repetitions and the five outcomes. Sensitivity scores averaged within-test-fold correlations across folds and repeats for every comparator.

### Paired-sensor evaluation

Simultaneous CGMacros recordings used shared midnight-aligned days with ≥80% expected readings per device and no missing run >30 min (42 participants, 255 matched days). Unchanged HbA1c heads from the other 12 cohorts, retaining source-selected penalties, yielded 252 heads across representations/checkpoints; daily predictions were averaged within participant/device. Between-device Spearman correlations were calculated per head, then averaged over checkpoints and sources. The 99,999 paired participant bootstrap draws retained all matched days and were shared across devices, representations, checkpoints and heads. Because agreement was assessed by rank correlation, systematic offsets between sensors did not affect ρ. In the analysis with matched sampling patterns, each Dexcom window was reduced to the grid positions observed in the same-day Libre window, using linearly interpolated Dexcom values at the 14% of these positions without a Dexcom reading, so that both sensors had identical observation masks; features and embeddings were recalculated, and the heads, cross-validation folds and bootstrap draws were unchanged.

### Incremental value of foundation-model embeddings

Embedding concatenation used the benchmark logistic/ridge procedure with a shared penalty. Five post hoc continuous-outcome estimators used embedding-only penalization (three features/intercept unpenalized through Frisch–Waugh–Lovell decomposition), nested stacking of an out-of-fold FM prediction as a fourth feature, source-fitted least-squares embedding residualization, or augmentation with three/ten source-fitted embedding principal components; the residualization and the principal components were fitted once to all source participants, without outcomes, and held fixed during penalty selection; residualization removes only the part of an embedding that is linearly explained by the three features. Stacking regenerated first-stage out-of-fold training predictions within every second-stage validation split. Except for embedding-only penalization, all combined columns shared the benchmark ridge penalty. Continuous increments used 99,999 paired target-participant draws with fixed heads. For classification, concatenation and analogous estimators were evaluated across the 12 tasks with the benchmark logistic configuration (C = 1, no tuning): a block-specific penalty that left the three-feature coefficients and the intercept unpenalized; stacking, in which the out-of-fold log-odds of an FM head (participant-grouped fivefold cross-validation) were added to the three features; least-squares residualization of the standardized embedding on the three features; and augmentation with three or ten embedding principal components. Their increments were calculated relative to the benchmark three-feature head with the 99,999 paired participant-cluster draws of the classification benchmark, and P values were adjusted by the Holm method within the 54 estimator–FM comparisons of each set of tasks (all 12 tasks, the six dysglycaemia tasks or the six insulin-resistance tasks). Every estimator was compared with a three-feature head fitted in the same way: the block-specific estimator with an unpenalized three-feature head (ordinary least squares or, for classification, unpenalized logistic regression; in Shanghai T2DM fitted within the same outer folds) and the other estimators with the benchmark three-feature head. In Shanghai T2DM, the unpenalized three-feature head had a higher pooled correlation than the benchmark head (+0.050; 95% CI, 0.013–0.087) but not a higher mean within-fold correlation (−0.017; 95% CI, −0.043 to 0.010).

### Statistical inference

Performance differences were defined as Δ = comparator minus three-feature model, including differences for augmented models. Reverse-coded contrasts and their interval limits were reoriented to this convention; only the gain from adding AC_Var is given as the three-feature model minus the two-feature model. The primary multiplicity family comprised 51 contrasts: ten comparators (the two-feature model and nine FM representations) across five benchmark settings, plus author-released GluFormer in Shanghai T2DM. Paired participant-cluster bootstrap draws (99,999 in every analysis, fixed before the reported runs) retained all windows and both CGMacros sensors. Target-participant draws were shared across representations, checkpoints, source directions and related outcomes, while fitted heads, selected penalties and checkpoint sets were held fixed. The resulting intervals quantify evaluation-participant uncertainty conditional on the fitted models; they do not incorporate uncertainty from training samples, hyperparameter selection, cross-validation splits or pretraining. Shared draws preserve dependence arising from reuse of participants for evaluation. The 156 transfer directions therefore do not represent 156 independent experiments, and inference to new cohorts remains limited.

Missing outcomes were omitted separately for each task. Matsuda transfer contexts shared the same Kobe draws. DI analyses sampled Hall and Kobe participants independently. Shanghai draws were shared across outcomes and cross-validation repetitions. Spearman correlations and AUROCs were calculated with each participant weighted by its bootstrap multiplicity, equivalent to duplicating the rows of sampled participants. Metrics were averaged across checkpoints before averaging across repetitions, outcomes or directions; within-cohort correlations used pooled out-of-fold predictions. Cross-validation folds were shared by all representations, and all random seeds are fixed in the released code.

Approximate two-sided P values were calculated from centred bootstrap errors using empirical tail probabilities and a plus-one correction. Holm adjustment was applied across the 51 primary contrasts, and a difference is described as statistically supported when its two-sided P value was below 0.05 after Holm adjustment within its family of contrasts. We additionally reported unadjusted bootstrap intervals and P values for comparisons between the three-feature and two-feature models to describe the contribution of AC_Var; because these five contrasts address a different question from the comparisons with FMs, they were also adjusted as a family of their own. Because the intervals are percentile intervals and the P values are based on centred bootstrap errors, the two can disagree for contrasts close to the threshold.

With 99,999 draws, the minimum attainable two-sided P value is 0.00002 (0.00102 after Holm adjustment over 51 contrasts); this resolution limit is not an exact estimate of the underlying tail probability. Unless otherwise specified, confidence intervals were pointwise percentile intervals calculated from finite paired differences, conditional on fixed heads, penalties and checkpoints.

To assess the consequence of conditioning on the fitted heads, a refit bootstrap (99,999 draws) resampled participants with replacement within every cohort and used the resample of a cohort wherever that cohort served as source or as target, in all representations, checkpoints, outcomes and settings (the 61 participants of the within-cohort Shanghai T2DM analysis were resampled as a separate set). In each draw, every head was refitted on the resampled source participants with the benchmark procedure, including selection of the ridge penalty with all copies of a participant kept in the same validation fold (logistic heads were refitted with C = 1), and was evaluated on the resampled target participants; in Shanghai T2DM, the nested cross-validation was repeated on the resample with participants as groups. Encoder checkpoints were fixed, and no metric was undefined in any draw. Because heads refitted on resamples are trained on fewer distinct participants (about 63%), the refit differences were centred slightly away from the point estimates; the refit interval was therefore defined as Δ ± 1.96 times their SD (the percentile interval is given in Supplementary Table 1), and Holm-adjusted P values under the refit bootstrap used a normal approximation with this SD. The spread of the refit differences may overstate the uncertainty of heads trained on samples of the original size. For the within-fold estimator in Shanghai T2DM, the correlation of each outer test fold was recalculated in every draw of the benchmark bootstrap (99,999 draws; out-of-fold predictions fixed); fold correlations that were undefined in a draw (0.03%) were set to zero.

Random-effects synthesis of HbA1c LOCO differences used paired cohort-level Δρ estimates and participant-bootstrap variances. Between-cohort variance was estimated by restricted maximum likelihood, and 95% confidence intervals used the Hartung–Knapp–Sidik–Jonkman method. Estimates were calculated across all targets, separately for T1DM and other targets, and after excluding targets with fewer than 20 participants. Because the LOCO heads share source cohorts, the cohort-level estimates are not independent, and this synthesis was regarded as auxiliary. Analyses used Python 3.12, NumPy 2.0.2, SciPy 1.17.1, pandas 2.3.3 and scikit-learn 1.8.0, and embeddings were extracted with PyTorch 2.5.1 (CGMformer additionally with Transformers 4.36.2); logistic-regression heads were fitted with scikit-learn 1.4.2 and NumPy 1.26.4.

### Alternative heads, learning curves and sensitivity analyses

We examined whether model ranking depended on the choice of prediction head. All alternatives used source-only hyperparameter selection and were applied to every FM representation. The evaluated alternatives included projection onto three or ten principal components, kernel ridge regression with a radial basis function kernel, and histogram gradient boosting. Principal components were fitted within source-training folds using full singular-value decomposition, with the component count limited by training sample size and feature dimension. Kernel ridge regression used γ = γ₀/d, where d is input dimension and γ₀ ∈ {0.03, 0.1, 0.3, 1, 3}, together with the original 17-value ridge penalty grid. Histogram gradient boosting used squared-error loss, learning rate 0.05, L2 regularization 1, no early stopping and random_state = 0. Hyperparameters were selected over 50 or 150 boosting iterations, maximum tree depth 2 or 3, and minimum leaf size 5 or 15. Selection minimized pooled source-validation SSE, except in Shanghai T2DM, where mean inner-fold MSE was retained to match its original pipeline.

Classification also tuned 11 half-decade C values from 10⁻³ to 10² by participant-grouped source-validation log loss and assessed participant AUROC from mean window probabilities; nonlinear heads were not used. Read-out contrasts used 99,999 paired target-participant draws with fixed heads; for continuous outcomes, the contrasts of the benchmark head retained the benchmark intervals. Predictions that were constant over the target participants, or over the participants of a bootstrap draw, were scored ρ = 0; no draw was excluded. Exploratory best-head comparisons took, for each FM and setting, the read-out with the best observed performance and compared it with the benchmark three-feature head. For about half of the FM heads the most regularized value of the tuned logistic C, the kernel width or the boosting configuration was selected, so the grids did not bracket the optimum on the regularized side.

HbA1c LOCO learning curves used cohort-stratified sampling without replacement of 25, 50, 100, 200 and 400 source participants (20 draws each) and the full pool (871–1,369), refitting the benchmark heads and evaluating them in the complete target cohorts. Target Δρ values were weighted by n − 3 across 13 cohorts, where n is target size (approximately the inverse variance of a Fisher-transformed correlation); the SD across the 20 subsamples is shown.

Recording-length analyses used Granada and REPLACE-BG, which provided long continuous CGM recordings. For each participant, the HbA1c measurement with the most eligible windows in the preceding 90 days was selected. An eligible day was a 24-h window with ≥80% of the readings achievable at the native sampling interval. Participants with ≥30 (Granada) or ≥60 (REPLACE-BG) eligible days were included; including all REPLACE-BG participants with ≥30 eligible days (n = 226) gave similar results (pooled Δρ < 0 for every FM representation and duration). Because at least 30 (Granada) or 60 (REPLACE-BG) eligible days were required, this analysis used its own selection of HbA1c measurements, which did not depend on the HbA1c values; participants with such long recordings may differ from the others. For d = 1, 2, 3, 5, 7, 10, 14, 21, and 30 days, daily features and embeddings were averaged over the d most recent eligible days. HbA1c was predicted separately within each cohort using ridge regression with five repetitions of nested fivefold cross-validation, training-fold standardization, and penalty selection by mean inner-fold MSE. Spearman ρ was calculated from pooled out-of-fold predictions and averaged across repetitions and checkpoints. Cohort-specific ρ and Δρ were pooled using n − 3 weights.

Sensitivity analyses excluded Kobe as source/target, removed Hall–Stanford transfers, excluded cohorts with <20 participants as targets or sources/targets, compared inverse-variance weighting within conditions or across pooled directions (weights, inverse bootstrap variances of each direction’s metric averaged over representations), and restricted to pairwise or LOCO transfer. Affected LOCO heads were refitted when Kobe or Hall–Stanford transfers were removed and when cohorts with <20 participants were excluded as sources; for the latter, refitting changed the five-condition composite Δρ by ≤0.002 and the HbA1c LOCO Δρ by <0.01 relative to retaining the original LOCO heads. Removing Hall–Stanford transfers also removed SSPG and refitted their HbA1c LOCO heads without the other cohort. HbA1c transfer was stratified by target T1DM status and native sampling interval, with equal within-stratum weights; CGMacros (mixed 5- and 15-min sampling) was excluded from the sampling-interval strata. Pairwise HbA1c transfer was also stratified by whether the source and target cohorts shared the sampling interval or the sensor family (Dexcom, Libre or iPro), again without CGMacros. Sensitivity analyses also scored classification at the participant level, from the mean window probability of the benchmark heads or with heads fitted and evaluated on participant-mean representations, and restricted classification to the six dysglycaemia or the six insulin-resistance tasks and continuous transfer to the HOMA-IR and SSPG conditions. Moreover, same-outcome transfer was repeated without the 31 Shanghai T2DM participants who had a recording in the pretraining corpus; with the eight cohorts outside that corpus; with the pairwise HbA1c and HOMA-IR transfers between cohorts that had not been analysed in earlier studies of the features (that is, without Kobe, Hall, Stanford and Shanghai T2DM); with weights proportional to the harmonic mean of the source and target sample sizes; with pairwise sources of at least 50 participants; and for subsets of the five conditions. In further analyses, the inputs were standardized with the mean and SD of the target cohort (in CGMacros also of each sensor) instead of the source cohort, without using target outcomes, and the Shanghai T2DM outcomes were divided into the four insulin and C-peptide concentrations and diabetes duration. These analyses reused the benchmark’s paired bootstrap draws (99,999).

### Embedding structure and information content

We examined the extent to which foundation-model embeddings encoded the three summary glucose features. For each checkpoint, embedding dimensions were predicted from mean glucose alone or mean + SD + AC_Var using degree-2 or degree-3 polynomial ridge regression under leave-one-cohort-out validation. Analyses used participant-level averages of features and embeddings from all 1,398 participant records. Embedding dimensions were standardized using source-cohort statistics. Polynomial degree and regularization were selected by inner leave-one-source-cohort-out validation, minimizing summed SSE across standardized embedding dimensions over the original ridge penalty grid. Forward-decoding R² was calculated as one minus the pooled squared prediction error divided by the error of a source-training-mean predictor, summed across dimensions and outer folds.

A separate descriptive analysis subtracted cohort-specific means from features and embeddings before validation to isolate within-cohort structure. Because this transformation used target-cohort features, although no clinical outcomes, it was not considered a deployable source-only procedure. Reverse decoding predicted individual glucose summary features from frozen embeddings using the benchmark ridge procedure. A post hoc nonlinear analysis used radial-basis-function kernel ridge regression with γ ∈ {1/64, 1/32, 1/16, 1/8, 1/4, 1/2, 1, 2}/d and 15 half-decade penalties between 10⁻⁵ and 10². Hyperparameters were selected within source cohorts. Most selected values for mean glucose and SD, and about 27% for AC_Var, lay at grid boundaries (210, 181 and 67 of 247 fits, respectively), limiting conclusions about the optimal nonlinear decoder; with a wider grid (19 values of γ between 2⁻¹²/d and 2⁶/d and 29 half-decade penalties between 10⁻⁸ and 10⁶), 22 of the 247 fits for AC_Var lay at a boundary and R² for AC_Var ranged from 0.035 to 0.378. Reverse-decoding R² was calculated against a source-training-mean reference using pooled out-of-fold SSE and also against the mean of each target cohort; the Spearman correlation between decoded and actual values was calculated within each target cohort and averaged over cohorts. In further analyses, the linear decoder was applied to single windows (each 24-h window decoded from its own embedding, leave-one-cohort-out; 5,465 windows), and linear and kernel decoders were trained within each of the seven cohorts with at least 50 participants (nested fivefold cross-validation grouped by participant, with ten repetitions, or three for the kernel decoder at the window level; participant and window level; kernel decoder with the wider grid).

The first principal component (PC1) of pooled standardized embeddings was oriented towards higher mean glucose, then correlated with participant mean glucose using Spearman ρ; its variance share was its eigenvalue divided by the sum of eigenvalues. Effective dimensionality was the covariance-eigenvalue participation ratio, (Σλᵢ)^2^/Σλᵢ^2^, calculated on the participant-level mean embeddings (N = 1,398 participants; d = 96 for CGM-JEPA and X-CGM-JEPA, 112 for GlucoPRISM and 128 for GlucoFM, GluFormer-tiny and CGMformer) and compared with 200 Gaussian matrices of the same N × d size and marginal variances (after standardization, equivalent to isotropic Gaussian noise of the same size, for which the expected ratio is approximately d/(1 + d/N), that is, 90, 104 and 117). Ratios were computed on standardized embeddings, pooled or after cohort centring (centred embeddings were standardized again), with constant dimensions removed first.

Within-person variation used 2,022 windows from 131 participants in CGMacros, Hall and Stanford. After pooled-window standardization, the within-person share of within-cohort variance was the summed squared deviation from participant means divided by that from cohort means across dimensions; the between-person share was its complement. CGMacros windows from both sensors were grouped by participant. In a further decomposition, the within-participant sum of squares was divided into differences between the two sensors of a participant (participant-by-sensor means around participant means; CGMacros only) and day-to-day variation (deviations from participant-by-sensor means). Matched CGMacros device identity was predicted from daily representations using training-fold standardization and the benchmark logistic configuration in participant-grouped fivefold validation. Device AUROC and the cross-device rank concordance of the HbA1c predictions were associated using Spearman correlation across ten representations (the three-feature model and nine FM representations), averaging checkpoints within FM, with exact two-sided permutation tests. The correlation was also calculated with one representation per FM (seven points: the three-feature model, GlucoPRISM, GlucoFM, GluFormer-tiny, and either the retrained CGM-JEPA and X-CGM-JEPA with the padding-excluded CGMformer extraction or the original checkpoints with the released extractor). Five sensor AUROCs lay between 0.994 and 1.000, so their order, on which a rank correlation depends, rests on differences of at most 0.006.

## Acknowledgments

The author used ChatGPT (OpenAI) and Claude (Anthropic) to help with editing and proofreading the manuscript, as well as with code.

## Author contributions

Conceptualization: HS; Methodology: HS; Investigation: HS; Visualization: HS; Writing – original draft: HS

## Data and code availability

CGMacros: PhysioNet, version 1.0.0 (https://doi.org/10.13026/3z8q-x658)^28^. Hall: PLOS Biology supplementary files S1 Data (CGM), S5 Data (clinical SQLite database) and S8 Data (oral glucose tolerance test glucose and insulin) of the source article (https://doi.org/10.1371/journal.pbio.2005143)^35^. Stanford: authors’ repository https://github.com/aametwally/Metabolic_Subphenotype_Predictor at commit 94d6479 (three of its four CSV files: CGM, metabolic tests and participant characteristics)^36^. Kobe: CGM data and analysis code at https://github.com/HikaruSugimoto/CGM_AC and figure source data at https://doi.org/10.5281/zenodo.15067145^24^. Colás: PLOS ONE supplementary S1 File (https://doi.org/10.1371/journal.pone.0225817.s001; Figshare https://figshare.com/articles/dataset/11398914)^37^. Granada (T1DiabetesGranada): Zenodo (https://doi.org/10.5281/zenodo.10050944)^38^, released under a data usage agreement on request. Shanghai T1DM and T2DM^39^: Figshare collection https://doi.org/10.6084/m9.figshare.c.6310860. HUPA-UCM: Mendeley Data, version 1 (https://doi.org/10.17632/3hbcscwz44.1)^40^. REPLACE-BG: The source of the data is Jaeb Center for Health Research^41^. REPLACE-BG: A Randomized Trial Comparing Continuous Glucose Monitoring With and Without Routine Blood Glucose Monitoring in Adults With Type 1 Diabetes. Retrieved from https://public.jaeb.org/datasets/diabetes. The analyses, content and conclusions presented herein are solely the responsibility of the authors and have not been reviewed or approved by the REPLACE-BG Study Group. BIG IDEAs: PhysioNet, version 1.1.2 (https://doi.org/10.13026/zthx-5212). mPRIME: Zenodo, version v1 (https://doi.org/10.5281/zenodo.11235373). AZT1D: Mendeley Data, version 1 (https://doi.org/10.17632/gk9m674wcx.1). Pretrained weights for GlucoPRISM and the reproduced GlucoFM, CGM-JEPA, X-CGM-JEPA and GluFormer-tiny encoders were obtained from the GlucoPRISM repository (https://anonymous.4open.science/r/glucoprism-4762; checkpoints 0–2)^22^, CGMformer checkpoint-30000 from the link in the official repository (https://github.com/YurunLu/CGMformer, commit 715c505), and author-released GluFormer Shanghai representations from https://github.com/Guylu/GluFormer (file demo/GluFormer_Representations_Shanghai_2023.csv). The original CGM-JEPA and X-CGM-JEPA checkpoints were obtained from https://huggingface.co/CRUISEResearchGroup/CGM-JEPA. The code that regenerates the reported values from these data is available at https://github.com/HikaruSugimoto/cgm_benchmark.

