## Supplementary file for "Foundation model representations for continuous glucose monitoring do not yet consistently outperform three interpretable features"

### Supplementary Table 1 | Benchmark contrast family: each comparator versus the three-feature model in the five settings

**a, Classification across cohorts (AUROC, percentage points; Mean + SD + AC_Var, 74.90; 99,999 bootstrap draws)**

| Comparator | Setting mean | Δ (95% CI) | P | Holm-adjusted P | Refit interval | Refit percentile interval | Refit Holm-adjusted P |
|---|---|---|---|---|---|---|---|
| Mean + SD | 72.46 | −2.44 (−4.08 to −0.92) | 0.00442 | 0.18 | −5.00 to 0.11 | −5.38 to −0.14 | 1.00 |
| GlucoPRISM[a] (best FM) | 73.57 | −1.33 (−2.98 to 0.27) | 0.11 | 1.00 | −5.50 to 2.84 | −5.80 to 3.14 | 1.00 |
| GlucoFM[r] | 69.34 | −5.56 (−8.21 to −2.98) | 0.00002 | 0.00102 | −10.92 to −0.19 | −11.31 to −0.17 | 1.00 |
| X-CGM-JEPA[a] | 69.08 | −5.81 (−8.35 to −3.24) | 0.00002 | 0.00102 | −11.25 to −0.38 | −12.70 to −1.62 | 1.00 |
| GluFormer-tiny[r] | 67.64 | −7.26 (−9.70 to −4.69) | 0.00002 | 0.00102 | −11.95 to −2.57 | −11.70 to −1.89 | 0.12 |
| CGMformer[a] (masked) | 67.12 | −7.78 (−10.31 to −5.22) | 0.00002 | 0.00102 | −12.99 to −2.56 | −12.59 to −1.68 | 0.16 |
| CGM-JEPA[a] | 67.10 | −7.79 (−10.47 to −5.13) | 0.00002 | 0.00102 | −13.42 to −2.17 | −14.39 to −3.00 | 0.31 |
| X-CGM-JEPA[r] | 66.07 | −8.83 (−11.88 to −5.84) | 0.00002 | 0.00102 | −13.69 to −3.97 | −14.71 to −4.84 | 0.0181 |
| CGM-JEPA[r] | 65.73 | −9.16 (−12.21 to −6.17) | 0.00002 | 0.00102 | −14.07 to −4.26 | −15.10 to −5.15 | 0.0126 |
| CGMformer[a] (released) | 63.22 | −11.68 (−14.49 to −8.82) | 0.00002 | 0.00102 | −17.18 to −6.18 | −15.76 to −4.31 | 0.00160 |

**b, Same-outcome transfer: HbA1c, HOMA-IR and SSPG across cohorts (Spearman ρ; Mean + SD + AC_Var, 0.436; 99,999 bootstrap draws)**

| Comparator | Setting mean | Δ (95% CI) | P | Holm-adjusted P | Refit interval | Refit percentile interval | Refit Holm-adjusted P |
|---|---|---|---|---|---|---|---|
| Mean + SD | 0.379 | −0.057 (−0.099 to −0.015) | 0.00786 | 0.28 | −0.121 to 0.006 | −0.110 to 0.018 | 1.00 |
| GluFormer-tiny[r] (best FM) | 0.396 | −0.040 (−0.091 to 0.012) | 0.13 | 1.00 | −0.124 to 0.044 | −0.120 to 0.050 | 1.00 |
| X-CGM-JEPA[a] | 0.380 | −0.056 (−0.119 to 0.007) | 0.0839 | 1.00 | −0.164 to 0.052 | −0.181 to 0.036 | 1.00 |
| GlucoFM[r] | 0.379 | −0.057 (−0.104 to −0.009) | 0.0174 | 0.57 | −0.142 to 0.028 | −0.158 to 0.014 | 1.00 |
| CGM-JEPA[a] | 0.375 | −0.061 (−0.122 to −0.0001) | 0.0466 | 1.00 | −0.169 to 0.046 | −0.182 to 0.034 | 1.00 |
| CGMformer[a] (masked) | 0.372 | −0.064 (−0.121 to −0.008) | 0.0239 | 0.76 | −0.161 to 0.032 | −0.185 to 0.011 | 1.00 |
| X-CGM-JEPA[r] | 0.370 | −0.066 (−0.129 to −0.001) | 0.0412 | 1.00 | −0.164 to 0.032 | −0.147 to 0.051 | 1.00 |
| CGM-JEPA[r] | 0.365 | −0.071 (−0.134 to −0.006) | 0.0279 | 0.82 | −0.172 to 0.030 | −0.157 to 0.047 | 1.00 |
| CGMformer[a] (released) | 0.363 | −0.073 (−0.126 to −0.020) | 0.00722 | 0.27 | −0.167 to 0.021 | −0.187 to 0.005 | 1.00 |
| GlucoPRISM[a] | 0.325 | −0.111 (−0.168 to −0.051) | 0.00034 | 0.0146 | −0.203 to −0.019 | −0.191 to −0.004 | 0.81 |

**c, Insulin sensitivity (Matsuda index), Kobe (Spearman ρ; Mean + SD + AC_Var, 0.288; 99,999 bootstrap draws)**

| Comparator | Setting mean | Δ (95% CI) | P | Holm-adjusted P | Refit interval | Refit percentile interval | Refit Holm-adjusted P |
| --- | --- | --- | --- | --- | --- | --- | --- |
| Mean + SD | 0.229 | −0.059 (−0.234 to 0.116) | 0.50 | 1.00 | −0.232 to 0.115 | −0.210 to 0.142 | 1.00 |
| CGM-JEPA[a] (best FM) | 0.287 | −0.001 (−0.219 to 0.215) | 0.99 | 1.00 | −0.229 to 0.227 | −0.263 to 0.196 | 1.00 |
| GlucoFM[r] | 0.277 | −0.011 (−0.174 to 0.154) | 0.89 | 1.00 | −0.186 to 0.164 | −0.171 to 0.182 | 1.00 |
| X-CGM-JEPA[a] | 0.266 | −0.021 (−0.243 to 0.202) | 0.85 | 1.00 | −0.243 to 0.200 | −0.259 to 0.186 | 1.00 |
| X-CGM-JEPA[r] | 0.227 | −0.061 (−0.252 to 0.140) | 0.54 | 1.00 | −0.266 to 0.144 | −0.247 to 0.165 | 1.00 |
| CGM-JEPA[r] | 0.213 | −0.074 (−0.272 to 0.134) | 0.47 | 1.00 | −0.282 to 0.133 | −0.251 to 0.167 | 1.00 |
| GlucoPRISM[a] | 0.161 | −0.127 (−0.283 to 0.041) | 0.11 | 1.00 | −0.308 to 0.054 | −0.258 to 0.105 | 1.00 |
| GluFormer-tiny[r] | 0.125 | −0.163 (−0.371 to 0.063) | 0.13 | 1.00 | −0.390 to 0.065 | −0.352 to 0.106 | 1.00 |
| CGMformer[a] (masked) | 0.075 | −0.213 (−0.462 to 0.054) | 0.0943 | 1.00 | −0.473 to 0.047 | −0.436 to 0.088 | 1.00 |
| CGMformer[a] (released) | 0.067 | −0.221 (−0.460 to 0.038) | 0.0721 | 1.00 | −0.473 to 0.032 | −0.433 to 0.075 | 1.00 |

**d, β-cell function (disposition index), Hall ↔ Kobe (Spearman ρ; Mean + SD + AC_Var, 0.403; 99,999 bootstrap draws)**

| Comparator | Setting mean | Δ (95% CI) | P | Holm-adjusted P | Refit interval | Refit percentile interval | Refit Holm-adjusted P |
| --- | --- | --- | --- | --- | --- | --- | --- |
| Mean + SD | 0.306 | −0.097 (−0.273 to 0.074) | 0.27 | 1.00 | −0.344 to 0.150 | −0.425 to 0.085 | 1.00 |
| GlucoPRISM[a] (best FM) | 0.333 | −0.070 (−0.229 to 0.082) | 0.37 | 1.00 | −0.305 to 0.165 | −0.355 to 0.121 | 1.00 |
| GluFormer-tiny[r] | 0.299 | −0.104 (−0.324 to 0.112) | 0.34 | 1.00 | −0.381 to 0.173 | −0.452 to 0.106 | 1.00 |
| GlucoFM[r] | 0.240 | −0.163 (−0.361 to 0.036) | 0.10 | 1.00 | −0.415 to 0.090 | −0.422 to 0.088 | 1.00 |
| X-CGM-JEPA[r] | 0.211 | −0.192 (−0.397 to 0.015) | 0.0653 | 1.00 | −0.502 to 0.118 | −0.593 to 0.043 | 1.00 |
| CGM-JEPA[r] | 0.194 | −0.209 (−0.417 to 0.003) | 0.0500 | 1.00 | −0.520 to 0.103 | −0.598 to 0.035 | 1.00 |
| CGMformer[a] (masked) | 0.171 | −0.232 (−0.517 to 0.065) | 0.11 | 1.00 | −0.580 to 0.116 | −0.643 to 0.051 | 1.00 |
| CGMformer[a] (released) | 0.163 | −0.240 (−0.529 to 0.061) | 0.10 | 1.00 | −0.588 to 0.108 | −0.641 to 0.053 | 1.00 |
| CGM-JEPA[a] | 0.162 | −0.241 (−0.465 to −0.015) | 0.0353 | 0.99 | −0.588 to 0.105 | −0.643 to 0.047 | 1.00 |
| X-CGM-JEPA[a] | 0.103 | −0.300 (−0.586 to 0.001) | 0.0390 | 1.00 | −0.642 to 0.042 | −0.640 to 0.038 | 1.00 |

**e, Insulin and C-peptide concentrations and diabetes duration, Shanghai T2DM (Spearman ρ; Mean + SD + AC_Var, 0.261; 99,999 bootstrap draws)**

| Comparator | Setting mean | Δ (95% CI) | P | Holm-adjusted P | Refit interval | Refit percentile interval | Refit Holm-adjusted P |
|---|---|---|---|---|---|---|---|
| Mean + SD | 0.189 | −0.072 (−0.136 to −0.009) | 0.0272 | 0.82 | −0.190 to 0.046 | −0.200 to 0.035 | 1.00 |
| GluFormer-tiny[r] (best FM) | 0.201 | −0.060 (−0.146 to 0.024) | 0.16 | 1.00 | −0.218 to 0.099 | −0.213 to 0.106 | 1.00 |
| CGM-JEPA[r] | 0.190 | −0.071 (−0.159 to 0.016) | 0.11 | 1.00 | −0.231 to 0.089 | −0.214 to 0.110 | 1.00 |
| X-CGM-JEPA[r] | 0.181 | −0.080 (−0.167 to 0.006) | 0.0689 | 1.00 | −0.238 to 0.078 | −0.212 to 0.107 | 1.00 |
| GlucoPRISM[a] | 0.181 | −0.080 (−0.151 to −0.009) | 0.0259 | 0.80 | −0.215 to 0.054 | −0.209 to 0.061 | 1.00 |
| CGM-JEPA[a] | 0.141 | −0.121 (−0.215 to −0.026) | 0.0145 | 0.49 | −0.282 to 0.041 | −0.275 to 0.049 | 1.00 |
| CGMformer[a] (released) | 0.137 | −0.125 (−0.210 to −0.038) | 0.00562 | 0.22 | −0.298 to 0.049 | −0.308 to 0.041 | 1.00 |
| CGMformer[a] (masked) | 0.135 | −0.126 (−0.218 to −0.036) | 0.00900 | 0.32 | −0.306 to 0.055 | −0.334 to 0.029 | 1.00 |
| X-CGM-JEPA[a] | 0.130 | −0.131 (−0.222 to −0.039) | 0.00660 | 0.26 | −0.293 to 0.031 | −0.284 to 0.041 | 1.00 |
| GlucoFM[r] | 0.126 | −0.135 (−0.213 to −0.056) | 0.00116 | 0.0487 | −0.272 to 0.002 | −0.264 to 0.011 | 1.00 |
| GluFormer[e] | 0.129 | −0.133 (−0.226 to −0.035) | 0.00676 | 0.26 | −0.307 to 0.042 | −0.267 to 0.083 | 1.00 |

Δ, comparator minus three-feature model (Mean + SD + AC_Var). Setting mean, the comparator’s setting mean. The best of the nine foundation model (FM) representations of each setting was identified from the results; the intervals are pointwise and are not adjusted for this selection. 95% CIs and P values come from the paired bootstrap in which the evaluated participants were resampled with the fitted prediction heads held fixed (conditional analysis; draws as stated for each part). The refit columns come from the refit bootstrap (99,999 draws), in which participants were resampled within every cohort and every head was refitted: refit interval, Δ ± 1.96 times the SD of the refit differences; refit percentile interval, 2.5th to 97.5th percentile of the refit differences; refit Holm-adjusted P, from a normal approximation with the SD of the refit differences. P values are two-sided, and the Holm adjustment was made across the 51 contrasts in each analysis. The upper limit of an interval is the largest comparator advantage compatible with the data under the corresponding bootstrap. CGMformer[a] (masked), padding positions excluded from attention and pooling; CGMformer[a] (released), released extractor, which includes padding positions; CGM-JEPA[a] and X-CGM-JEPA[a], original author checkpoints (one each; input z-scored with the constants of their pretraining data). Superscripts indicate encoder provenance: [a], author-released checkpoint; [r], common-corpus retrained version; [e], author-released embeddings (GluFormer, Shanghai T2DM only).

### Supplementary Table 2 | Performance by outcome within each benchmark setting

#### a, Classification across cohorts (mean AUROC, %)

| Outcome | Mean + SD + AC_Var | Mean + SD | GlucoPRISM[a] | GlucoFM[r] | CGM-JEPA[r] | CGM-JEPA[a] | X-CGM-JEPA[r] | X-CGM-JEPA[a] | GluFormer-tiny[r] | CGMformer[a] (masked) | CGMformer[a] (released) | GluFormer[e] |
|---|---|---|---|---|---|---|---|---|---|---|---|---|
| Dysglycaemia (6 tasks) | 77.24 | 75.51 | 79.81 | 72.58 | 70.01 | 70.69 | 70.51 | 71.30 | 71.29 | 70.41 | 66.53 | – |
| Insulin resistance (6 tasks) | 72.55 | 69.40 | 67.32 | 66.11 | 61.46 | 63.52 | 61.63 | 66.87 | 63.99 | 63.83 | 59.90 | – |

#### b, Same-outcome transfer: HbA1c, HOMA-IR and SSPG across cohorts (mean Spearman ρ)

| Outcome and transfer | Mean + SD + AC_Var | Mean + SD | GlucoPRISM[a] | GlucoFM[r] | CGM-JEPA[r] | CGM-JEPA[a] | X-CGM-JEPA[r] | X-CGM-JEPA[a] | GluFormer-tiny[r] | CGMformer[a] (masked) | CGMformer[a] (released) | GluFormer[e] |
|---|---|---|---|---|---|---|---|---|---|---|---|---|
| HbA1c, pairwise (156 directions) | 0.512 | 0.513 | 0.389 | 0.386 | 0.496 | 0.422 | 0.499 | 0.429 | 0.455 | 0.381 | 0.370 | – |
| HbA1c, LOCO (13 targets) | 0.528 | 0.533 | 0.492 | 0.543 | 0.548 | 0.519 | 0.552 | 0.524 | 0.511 | 0.459 | 0.486 | – |
| HOMA-IR, pairwise (12 directions) | 0.414 | 0.354 | 0.285 | 0.352 | 0.268 | 0.317 | 0.286 | 0.324 | 0.336 | 0.256 | 0.232 | – |
| HOMA-IR, LOCO (4 targets) | 0.413 | 0.361 | 0.329 | 0.326 | 0.262 | 0.312 | 0.272 | 0.313 | 0.360 | 0.308 | 0.310 | – |
| SSPG, pairwise (2 directions) | 0.312 | 0.132 | 0.131 | 0.287 | 0.251 | 0.304 | 0.242 | 0.310 | 0.318 | 0.453 | 0.417 | – |

#### c, Insulin sensitivity (Matsuda index), Kobe (Spearman ρ)

| Source cohort and training outcome | Mean + SD + AC_Var | Mean + SD | GlucoPRISM[a] | GlucoFM[r] | CGM-JEPA[r] | CGM-JEPA[a] | X-CGM-JEPA[r] | X-CGM-JEPA[a] | GluFormer-tiny[r] | CGMformer[a] (masked) | CGMformer[a] (released) | GluFormer[e] |
|---|---|---|---|---|---|---|---|---|---|---|---|---|
| CGMacros HOMA-IR | 0.242 | 0.241 | 0.063 | 0.305 | 0.088 | 0.294 | 0.127 | 0.306 | 0.282 | 0.239 | 0.144 | – |
| Hall HOMA-IR | 0.301 | 0.264 | 0.159 | 0.296 | 0.156 | 0.284 | 0.180 | 0.247 | 0.142 | −0.165 | −0.148 | – |
| Hall SSPG | 0.384 | 0.314 | 0.117 | 0.301 | 0.298 | 0.272 | 0.309 | 0.241 | 0.044 | 0.055 | 0.073 | – |
| Hall three-point Matsuda index | 0.325 | 0.300 | 0.244 | 0.294 | 0.312 | 0.267 | 0.307 | 0.203 | 0.146 | 0.093 | 0.094 | – |
| Stanford SSPG | 0.171 | −0.007 | 0.226 | 0.255 | 0.159 | 0.300 | 0.163 | 0.295 | −0.084 | −0.026 | −0.043 | – |
| mPRIME HOMA-IR | 0.303 | 0.264 | 0.156 | 0.209 | 0.267 | 0.305 | 0.277 | 0.307 | 0.219 | 0.253 | 0.282 | – |

#### d, β-cell function (disposition index), Hall ↔ Kobe (Spearman ρ)

| Transfer direction | Mean + SD + AC_Var | Mean + SD | GlucoPRISM[a] | GlucoFM[r] | CGM-JEPA[r] | CGM-JEPA[a] | X-CGM-JEPA[r] | X-CGM-JEPA[a] | GluFormer-tiny[r] | CGMformer[a] (masked) | CGMformer[a] (released) | GluFormer[e] |
|---|---|---|---|---|---|---|---|---|---|---|---|---|
| Hall oral DI → Kobe clamp DI | 0.317 | 0.303 | 0.378 | 0.261 | 0.164 | 0.133 | 0.172 | 0.110 | 0.271 | 0.154 | 0.148 | – |
| Kobe clamp DI → Hall oral DI | 0.489 | 0.309 | 0.288 | 0.219 | 0.225 | 0.190 | 0.251 | 0.095 | 0.327 | 0.188 | 0.178 | – |

#### e, Insulin and C-peptide concentrations and diabetes duration, Shanghai T2DM (mean Spearman ρ)

| Outcome | Mean + SD + AC_Var | Mean + SD | GlucoPRISM[a] | GlucoFM[r] | CGM-JEPA[r] | CGM-JEPA[a] | X-CGM-JEPA[r] | X-CGM-JEPA[a] | GluFormer-tiny[r] | CGMformer[a] (masked) | CGMformer[a] (released) | GluFormer[e] |
|---|---|---|---|---|---|---|---|---|---|---|---|---|
| Fasting C-peptide | 0.268 | 0.255 | 0.128 | 0.173 | 0.257 | 0.163 | 0.271 | 0.157 | 0.103 | 0.081 | 0.090 | 0.116 |
| 2-h C-peptide | 0.354 | 0.375 | 0.357 | 0.184 | 0.276 | 0.188 | 0.281 | 0.156 | 0.270 | 0.072 | 0.099 | 0.429 |
| Fasting insulin | −0.059 | −0.028 | 0.007 | 0.080 | 0.091 | 0.069 | 0.049 | 0.053 | 0.052 | 0.037 | 0.053 | −0.057 |
| 2-h insulin | 0.301 | 0.173 | 0.130 | 0.169 | 0.215 | 0.178 | 0.186 | 0.171 | 0.146 | 0.137 | 0.187 | 0.238 |
| Diabetes duration | 0.443 | 0.172 | 0.281 | 0.025 | 0.111 | 0.105 | 0.118 | 0.113 | 0.437 | 0.351 | 0.254 | −0.084 |

Values are means over checkpoints and over the tasks, transfer directions or cross-validation repetitions of each row; the setting means in Fig. 2a are the equally weighted means of the rows of each part. The 11 benchmark representations are Mean + SD + AC_Var, Mean + SD and the nine foundation model representations. CGMformer[a] (masked), padding positions excluded from attention and pooling; CGMformer[a] (released), released extractor, which includes padding positions; CGM-JEPA[a] and X-CGM-JEPA[a], original author checkpoints (one each; input z-scored with the constants of their pretraining data). LOCO, leave-one-cohort-out; DI, disposition index; –, not evaluated. Superscripts indicate encoder provenance: [a], author-released checkpoint; [r], common-corpus retrained version; [e], author-released embeddings (GluFormer, Shanghai T2DM only).
